# Estimated Impact of Medicaid Work Requirements on Overdose Deaths and Costs: A Simulation Modeling Study

**DOI:** 10.64898/2026.12.14.26370435

**Authors:** Avik Chatterjee, Hana Zwick, Jocelyn Vititow, Sarah Gordon, Benjamin P. Linas

## Abstract

**Importance:** Overdose contributes substantially to mortality in the US, though medications for Opioid Use Disorder decrease overdose death risk. Medicaid is the largest single payer of coverage for individuals on medications for Opioid Use Disorder (MOUD). Work requirements for Medicaid coverage and associated coverage losses may decrease access to medications for Opioid Use Disorder access.

**Objective:** To estimate the impact of Medicaid work requirements on overdose mortality and health care and carceral costs.

**Design:** Population-based state-transition simulation modeling

**Setting:** United States (n=1,939,088), Massachusetts (n=95,827), Kentucky (n=78,150)

**Participants:** Population using opioids and enrolled in Medicaid as of January 2026.

**Interventions:** We modeled two scenarios: (1) No work requirements and (2) implementation of federal work requirements. We included sensitivity analyses across a range of coverage loss scenarios.

**Measurements:** Person-time on MOUD, fatal overdoses, and healthcare costs over 1- and 5-year time horizons.

**Results:** Over five years of work requirements in Massachusetts, we projected a 43.6% decline in time on MOUD, 1,009 additional fatal overdoses (+18.6%) and $237 million in additional costs (+2.5%). In Kentucky, we estimated a 31.8% decline in time on MOUD, 409 additional fatal overdoses (+8.9%), and $91 million in additional costs (+1.1%). In exploratory national analyses, we estimated a 30.3% decline in time on MOUD, 15,618 additional fatal overdoses (+12.4%), and $1.7 billion in additional costs (+0.9%). Improved state-level exemption verification to reduce coverage loss is projected to mitigate mortality increases, but mortality and costs were higher under work requirements in all modeled scenarios.

**Limitations:** A lack of high-quality data for additional states and jurisdictions

**Conclusions:** Medicaid work requirements will likely increase overdose deaths and societal costs of the opioid use epidemic. States can mitigate those impacts by making it easier for eligible individuals with OUD to qualify for exemptions to work requirements.

**Funding:** National Institutes of Health

**Key Points:** **Question:** How will Medicaid work requirements affect access to medications for opioid use disorder, overdose deaths, and costs?

**Findings:** In the first year after work requirement implementation, a simulation model predicted a 20% decrease in person-time on medications and 2,147 additional overdose deaths among Medicaid enrollees, compared to a modeled scenario without work requirements. Modeled costs were 2% higher. In sensitivity analyses, states could reduce but not eliminate excess overdose deaths and costs under work requirements.

**Meaning:** States and health systems should pursue strategies to support Medicaid enrollment to mitigate projected increases in overdose deaths and costs resulting from work requirements.

## Introduction

Although over 800,000 people died of drug overdose between 2015 and 2024, overdose death rates have been decreasing since 2023 in part due to expanded access to Medications for Opioid Use Disorder (MOUD).^1^ MOUD, including methadone, buprenorphine, and naltrexone, reduce drug use and mortality by as much as 50%.^2,3^ Of the nearly two million people with Opioid Use Disorder (OUD) in the United States (US), roughly 40% are covered by Medicaid^4^ and Medicaid covers over half of individuals who receive MOUD.^5^

The recently passed One Big Beautiful Bill Act (OBBBA, or HR1) imposes “community engagement” requirements on individuals enrolled through the Affordable Care Act Medicaid expansion pathway in states that expanded Medicaid to low-income adults. These community engagement requirements (commonly known as “work requirements”) condition eligibility for Medicaid on completion and reporting of at least 80 hours per month of qualifying activities, such as work, education, or community service. The Congressional Budget Office estimates that 11.8 million people will lose Medicaid coverage over the next decade due to HR1 provisions.^6^ While HR1 includes exemptions from work requirements for a variety of groups, including individuals with substance use disorders (SUDs), how states will operationalize those exemptions is not clear. In states that have previously implemented Medicaid work requirements, many eligible individuals have lost Medicaid coverage.^7,8^ Work requirements may result in loss of coverage and MOUD access among individuals with OUD, increasing risks for overdose deaths. In this study, we utilized a simulation model to estimate the impact of HR1 Medicaid work requirements on overdose deaths and costs to the healthcare sector.

## Methods

The Boston University Medical Campus and Boston Medical Center Institutional Review Board deemed the Researching Strategies to Prevent Overdose Deaths (RESPOND) model study exempt from review because it was not human participant research.

### Analytic Overview

We used simulation modeling to project clinical and economic outcomes of implementing work requirements over 1- and 5-year time horizons. We estimated costs from a modified societal perspective that encompassed healthcare and carceral costs.

We utilized two simulation models. First, we developed a Medicaid Coverage Estimation Model **(eFigure1)**. This model included bi-directional movement on and off Medicaid, representing historical maintenance or loss of health insurance coverage, and projected total weeks with and without Medicaid. Second, we used the RESPOND model **(eFigures 2-3)** to simulate the clinical progression of the population who use opioids with and without Medicaid coverage, projecting per-week clinical and economic outcomes.

We integrated the outputs of the two models to estimate outcomes under two policy scenarios: 1. No federal work requirement, in which we assumed that Medicaid coverage continued at baseline levels; and 2. with a federal Medicaid work requirement, in which we modeled implementation of work requirements with exemptions for OUD. Finally, we modeled outcomes across a range of assumed Medicaid coverage loss scenarios.

### Medicaid Coverage Estimation Model

#### Population

We developed simulated cohorts of people with OUD enrolled in Medicaid in Massachusetts, Kentucky, and the United States **(eFigure4, eTable1)**. We selected Massachusetts, an urban, northeastern state, and Kentucky, a rural Appalachian state, to assess the impact of work requirements in diverse settings. We used published reports of the number of individuals with Medicaid coverage who had a claims-supported OUD diagnosis in these jurisdictions (“known OUD”).^9^ We used capture-recapture methodology—a method we have previously used to estimate the proportion of a population with OUD—to estimate an “unknown OUD” population representing those who have OUD, and carry overdose death risk, but do not have recent claims documenting an OUD diagnosis.^10,11^ From each group, we removed the population meeting work requirements already (40%), assuming a 90% success rate in reporting this work.^12,13^ We then excluded individuals who would qualify for a categorical exemption from Medicaid work requirements for a reason other than SUD: age <19 or >65 years old; parental or caregiver status; disability status, assuming these are mutually exclusive. The remaining cohort represented individuals who would be subject to work requirements unless granted an SUD-related exemption.

#### Coverage Estimation Model and Strategies

The Coverage Estimation Model provides time-updated projections of the proportion of the population that would maintain Medicaid coverage, accounting for historical baseline Medicaid churn.^14^ The model uses a weekly time step, with the simulated cohort disenrolling, or re-enrolling. We modeled the same two main scenarios as above, with and without a work requirement. The additional coverage loss under the work requirement is integrated in two ways: movement onto Medicaid is lower at all times due to difficulty obtaining eligibility (estimated by scaling historical churn by the initial proportion keeping Medicaid in each scenario), and ‘event’ weeks are incorporated every 26 weeks to represent eligibility re-determination periods. All churn parameters can be found in **eTable2**.

#### Work requirement exemption eligibility determination

The output of the model was the proportion of total person-time spent in each state (Medicaid or No Medicaid). We based expected rates of successful eligibility determination on data from Arkansas’s previous implementation of Medicaid work requirements.^12^ We assumed state agencies would attempt to automatically verify work requirement exemption eligibility using health insurance claims data or other data sources, (i.e. “ex parte” verification) with an estimated 90% success rate.^12,15^ Only the population with “known” OUD is eligible for ex parte exemption, because the “unknown” population by definition has no claims for OUD. “Unknown” individuals may self-report their OUD for exemption verification in 2027, and after 2027, may do so once per enrollment period but then will require supplemental provider verification.^15^ We therefore estimated that 30% of this group would be able to successfully self-attest.^15^

### RESPOND Model – approach to projecting outcomes related to opioid use

#### Model Structure

The RESPOND model is a cohort-based state transition model that simulates the clinical and health economic outcomes of high-risk opioid use. For more details on RESPOND, please refer to the Supplemental File **(eTables 3-15, eFigure5)** and past literature.^16–19^ The model can be accessed at https://github.com/SyndemicsLab/respond. Key outputs of RESPOND for this analysis included person-time using substances, person-time engaged with MOUD, nonfatal overdoses, overdose mortality, healthcare costs, and carceral costs.

#### Data and Parameter Estimation

RESPOND parameters governing the natural history of untreated OUD are informed by the published medical literature **(Table 1).**^16–21^ Bidirectional movement between active (relapse) and nonactive (remission) drug use while receiving MOUD were the National Institute on Drug Abuse Clinical Trials Network CTN-051 study.^22^ We used jurisdictionally specific administrative records and real-world data to inform treatment-seeking behaviors. For Massachusetts, we used the Massachusetts Public Health Data Warehouse (PHD), a longitudinally linked administrative records database that includes service encounter data from more than 16 statewide agencies. PHD data include overdose, overdose mortality, and treatment utilization. For Kentucky, we used a dashboard from the Healing Communities Study.^23^ US treatment-seeking rates were informed by Kentucky and Massachusetts. All costs are discounted by 3% based on the real rate of return on long-term government debt^24^ and standardized to 2023, and are stratified into healthcare, pharmaceutical, treatment, and overdose costs **(eTables 16-21)**.

**Table 1:** Researching Effective Strategies to Prevent Opioid Deaths (RESPOND) model parameters. Input parameters are shown for both the RESPOND model and the Coverage Estimation model. Parameters are presented by jurisdiction, and sources are presented in the far right column. RESPOND model parameters include uptake of medications for opioid use disorder, incarceration, and overdose, all in rates per month per 1,000 people in the simulation. Coverage Estimation model parameters include all parameters utilized to obtain a final population size of individuals on Medicaid with opioid use disorder.

| **Parameter** | **Value - Massachusetts** | **Value – Kentucky** | **Value – United States** | **Source** |
|---|---|---|---|---|
|  | **RESPOND MODEL** |  |  |  |
|  | Movement to MOUD or Corrections from No Treatment, monthly rate per 1000 people<br>*Mean (Range)* |  |  |  |
| To Buprenorphine | 51 (26 – 109) | 39 (32 – 53) | 28 (12 – 42) | Calibration |
| To Methadone | 16 (12 – 22) | 6 (4 – 7) | 6 (2 – 10) | Calibration |
| To Naltrexone | 14 (12 – 16) | 9 (6 – 13) | 5 (3 – 7) | Calibration |
| To Corrections | 22 (7 – 42) | 24 (8 – 40) | 9 (3 – 16) | Calibration |
|  | Overdose, monthly rate per 1000 people, active injection<br>*Mean (Range)* |  |  |  |
| No Treatment | 43 (35 - 48) | 44 (37 – 61) | 46 (34 – 64) | Calibration |
| Buprenorphine | 26 (7 - 38) | 33 (10 – 68) | 38 (6 – 69) | Calibration |
| Methadone | 16 (1 – 38) | 34 (5 - 60) | 33 (1 – 65) | Calibration |
| Naltrexone | 14 (3 – 34) | 42 (11 – 77) | 43 (3 – 82) | Calibration |
| Corrections | 26 (9 – 38) | 42 (19 – 73) | 43 (9 – 78) | Calibration |
|  | **COVERAGE ESTIMATION MODEL** |  |  |  |
|  | Base Medicaid OUD Population (Observed) |  |  |  |
| Known OUD on Medicaid | 74,128 | 79,794 | 1,500,000 | Medicaid Report, Appendix C<sup>9</sup> |
| Proportion of Known OUD on MOUD | 0.82 | 0.75 | 0.66 | Medicaid Report, Appendix C<sup>9</sup> |
| Residential treatment | 2,872 | 285 | 29,672 | TEDS-A, 2022 |
| Proportion of Residential treatment also on MOUD | 0.45 | 0.45 | 0.45 | TEDS-A, 2023 |
|  | Eligibility Exclusions |  |  |  |
| Proportion parents/pregnant | 0.02 | 0.02 | 0.02 | Medicaid Report, Appendix A<sup>9</sup> |
| Proportion below 19 or above 65 | 0.05 | 0.05 | 0.05 | Medicaid Report, Appendix A<sup>9</sup> |
| Proportion with co-occurring disability | 0.1 | 0.1 | 0.1 | Medicaid Report, Appendix A<sup>9</sup> |
|  | Eligible Known OUD Population |  |  |  |
| Final known OUD and Medicaid population subject to work requirements | 61,526 | 66,229 | 1,245,000 | Calculated |
|  | Adjusting for Under-Identification of OUD |  |  |  |
| Medicaid OUD prevalence | 4% | 5% | 4% | Medicaid Report, Appendix C<sup>9</sup> |
| Jurisdiction OUD prevalence | 6.23% | 5.9% | 6.23% | CRC – MA<br>CRC – KY<sup>10,11</sup> |
| Un-Identified OUD and Medicaid population | 34,301 | 11,921 | 694,088 | Calculated |
|  | Total OUD Population (Modeled) |  |  |  |
| Final total OUD and Medicaid population subject to work requirements | 95,827 | 78,150 | 1,939,088 | Calculated |

#### RESPOND simulations

We used RESPOND to simulate the clinical progression of the simulated cohort under two assumptions: 1) with Medicaid coverage—people using opioids could seek treatment for their substance use at rates that reflect historical treatment seeking in the population; 2) without Medicaid coverage—people using opioids could not seek treatment because they did not have insurance to pay for their care. Incarceration is possible at any point in either strategy, and is more likely when individuals are not in treatment or are actively using opioids. Coverage status does not impact incarceration rates.

#### Sensitivity Analyses

We used an empirical calibration approach to fit simulation outcomes to real world historic trends in the size of the population with OUD. We calibrated Massachusetts and Kentucky to overdose mortality and monthly counts of people on MOUD. For the US, we did not have reliable targets for MOUD utilization, so we calibrated to overdose mortality and used rates of seeking MOUD in Massachusetts and Kentucky as prior distributions for calibration. We generated thousands of parameter sets that produce realistic RESPOND outcomes for each jurisdiction **(eTable22)**. We sampled from the calibrated parameter sets to obtain 1,000 sets that we then ran the RESPOND strategies on, creating a sensitivity analysis varying our calibrated RESPOND parameters.

### Integration of Medicaid Coverage Model and RESPOND – Projecting Primary Outcomes

To integrate the results of the two simulations, we took a weighted average of the “with Medicaid” and “without Medicaid” RESPOND runs based on the proportions from the Coverage Estimation Model **(eFigure6)**.

#### Scenario Analyses

To model variation in state-level success with *ex parte* verification and self-attestation, we modeled a range of coverage loss scenarios with ranges centered on evidence-informed estimates to explore uncertainty.^12^ These included high coverage loss (26–34%) and low coverage loss (5–12%) scenarios, no self-report option (18-29% loss), no *ex parte* data available (61-66% loss), nobody in the population meeting the work requirement (19-31% loss), and a worst-case scenario of all Medicaid coverage being lost for this population (100% loss). We also ranged coverage by self-attestation success rates and the frequency of eligibility re-determination (expected to be every six months, ranged from three to twelve).

Finally, to address the potential that individuals may be able to find alternative insurance coverage and maintain MOUD access, we ran a sensitivity analysis in which 20% of those who lost Medicaid coverage in the simulated cohorts maintained MOUD access via alternative insurance. This estimate of 20% was drawn from a report on Medicaid unwinding^25^ after COVID-related continuous enrollment, and we varied the rate from 12% to 28% (upper limit based on a KFF report).^26^

## Results

### United States

In the US, over one year, work requirements reduced person-weeks on Medicaid and MOUD by 19.8% each and increased incarceration by 18% and active use by 8.5%. This resulted in 18,003 additional nonfatal overdoses (+12%), 2,646 additional fatal overdoses (+12%), and $296 million in additional costs (+0.8%). Over five years, work requirements resulted in 30.3% fewer person-weeks on Medicaid and MOUD, 106,277 additional nonfatal overdoses (+12.4%), 15,618 additional fatal overdoses (+12.4%), and $1.7 billion in additional costs (+0.9%) **(Figure 1)**.

**Figure 1:**
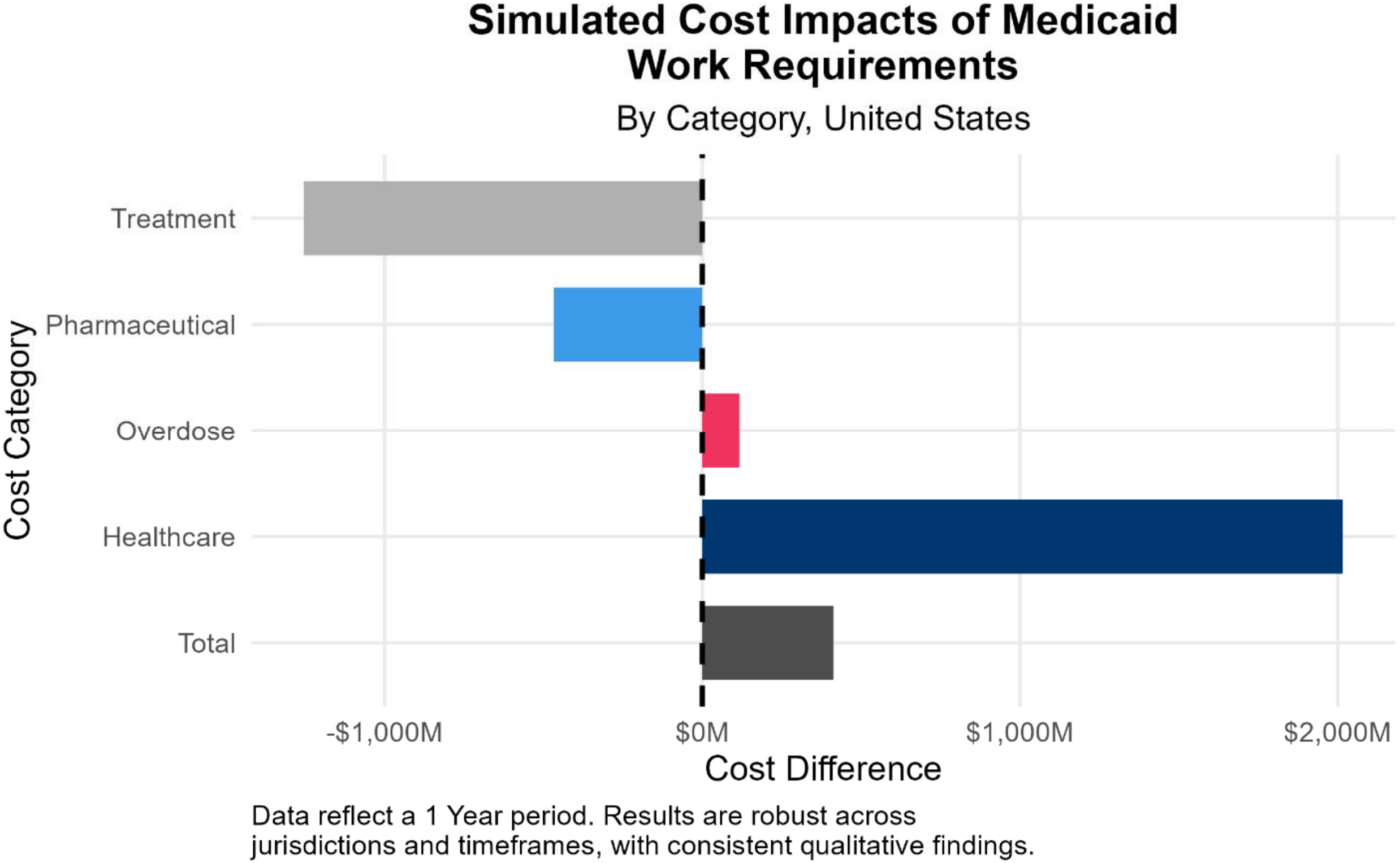
Changes in costs by category in a simulated cohort of individuals in the United States with Medicaid and opioid use disorder after implementation of work requirements. Bar graph showing cost differences of implementing work requirements vs. not implementing work requirements. The vertical line at $0 is representative of no difference between the scenarios. Bars to the left indicate cost savings from implementing work requirements, and bars to the right indicate additional costs. The final bar sums all of the top four bars, which are different cost categories. Categories include treatment costs (directly related to care for opioid use disorder), overdose costs, pharmaceutical costs (of medications for opioid use disorder only), and healthcare costs (including all general healthcare utilization not captured in other categories). Data reflect the United States projected over a 1-year period. Results are robust across jurisdictions and timeframes, with consistent qualitative findings.

### Massachusetts

In Massachusetts, over one year, work requirements reduced person-weeks on Medicaid and MOUD by 27.6% each, increased incarceration by 19%, and increased active use by 12.6%. This resulted in 1,126 additional nonfatal overdoses (+17.5%), 165 additional fatal overdoses (+17.5%), and $38.9 million in additional costs (+2.1%). Over five years, work requirements resulted in 6,863 additional nonfatal overdoses (+18.6%), 1,009 additional fatal overdoses (+18.6%), and $237.3 million in additional costs (+2.5%).

### Kentucky

In Kentucky, over one year, work requirements reduced person-weeks on Medicaid and MOUD by 19% each, increased incarceration by 5%, and increased active use by 5.4%. This resulted in 431 additional nonfatal overdoses (+7.5%), 63 additional fatal overdoses (+7.5%), and $14.2 million in additional costs (+0.9%). Over five years, work requirements resulted in 2,784 additional nonfatal overdoses (+8.9%), 409 additional fatal overdoses (+8.9%), and $91.4 million in additional costs (+1.1%).

### Scenario Analyses

When we varied total coverage loss **(Figure 2)** and self-attestation success rates **(Figure 3)**, higher coverage loss was associated with increased fatal overdoses. Compared with the no-work-requirements scenario, fatal overdoses increased by 11–24% in Massachusetts (low to high coverage loss), 3–12% in Kentucky, and 10–23% in the US. **(eTables 23-24)**. We also varied the frequency of eligibility re-determination and found that prolonging the period between redeterminations to once per year decreased fatal overdoses by 2-5% compared to every six months **(eFigure7)**.

**Figure 2:**
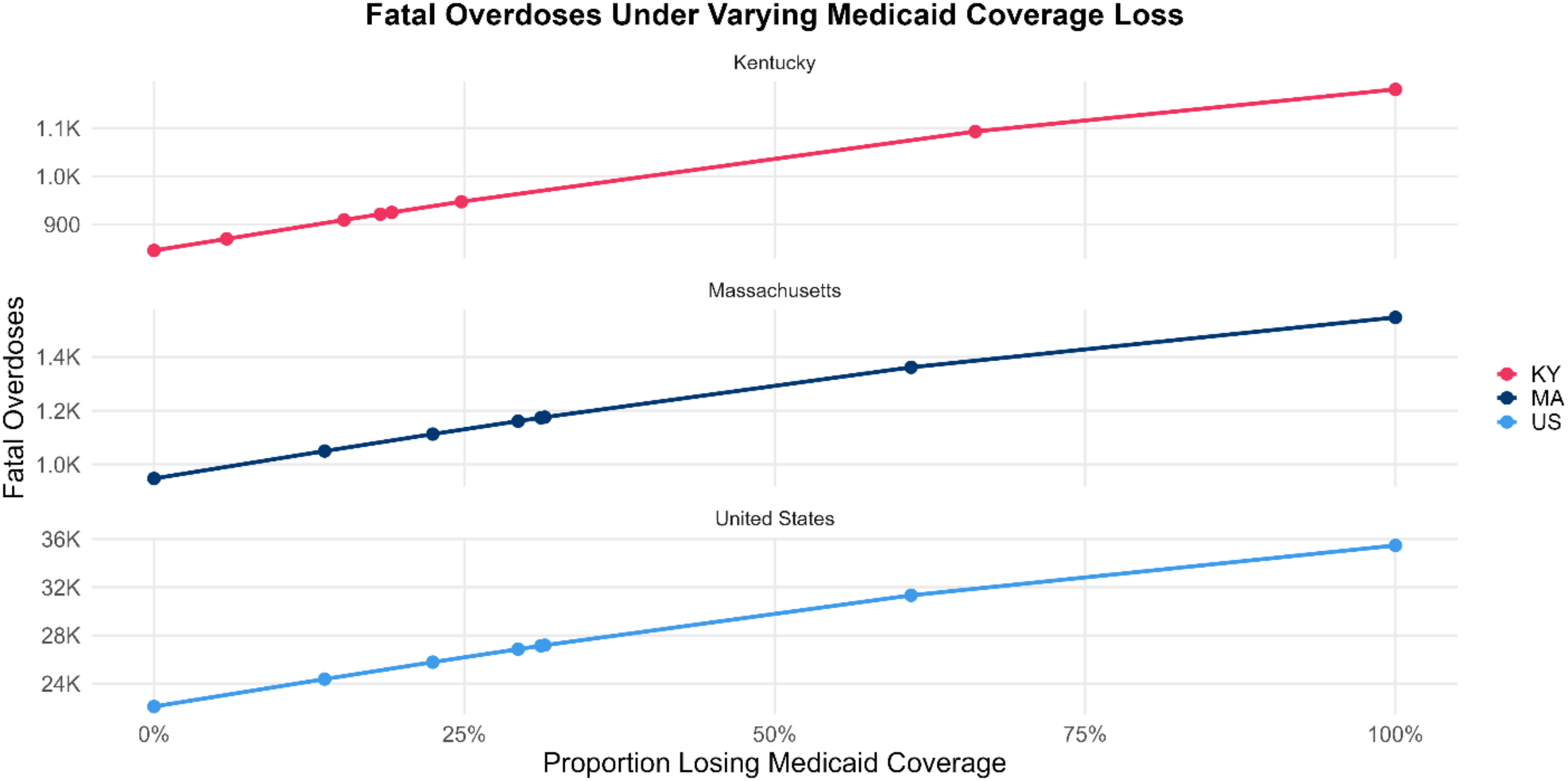
Scenario modeling of fatal overdose death estimates under varying rates of Medicaid coverage loss Line graph showing fatal overdoses associated with different proportions of the population losing access to Medicaid coverage, with loss calculated for the x-axis only as attributable to HR1 (ie above and beyond regular churn). Line graph showing fatal overdoses associated with different proportions of the population losing access to Medicaid coverage, with loss calculated for the x-axis only as attributable to HR1 (ie above and beyond regular churn). Coverage loss estimates are defined as follows, by scenario, written as ‘Scenario, Massachusetts/United States Coverage Loss, Kentucky Coverage Loss’: No HR1, 0%, 0%; High Coverage, 12%, 5%; Expected Coverage, 22%, 15%; No Self-Report Available, 29%, 18%; Nobody Working, 31%, 19%; Low Coverage, 34%, 26%; No Claims Data Available, 61%, 66%; All Coverage Lost, 100%, 100%.

Finally, over one year in the US, we estimated that if 20% of individuals are able to find alternative insurance coverage, work requirements would result in 15.4% fewer weeks on Medicaid, 9.8% additional fatal overdoses, and a 0.6% increase in overall costs. Full results for the US, Massachusetts and Kentucky are presented in eTables 26-28.

### Sensitivity Analyses

No probabilistic sensitivity analyses qualitatively changed the outcomes. Credible intervals are presented in **Table 2**.

**Table 2:** Estimated changes in Medicaid coverage, time on Medications for Opioid Use Disorder (MOUD) and related outcomes after House Resolution 1 (HR1) work requirements go into effect January 1, 2027 in a simulated cohort in Massachusetts and Kentucky. Results are shown for two states (MA and KY), with two scenarios in each state (Status Quo and Expected change given HR1 implementation), over both 1- and 5-year periods. The Status Quo column presents raw results and uncertainty where available for each outcome. The Expected column presents the incremental change from Status Quo to Expected, both in raw counts with uncertainty where available as well as in percentage. Weeks on Medicaid (and not on Medicaid) are multiplied by weekly outcomes from RESPOND Medicaid and No Medicaid runs, then summed by strategy, state, and time horizon to obtain final results.

|  | **Massachusetts** |  | **Kentucky** |  | **United States** |  |
|  | **Status Quo**<br>(Counts) | **Expected**<br>(Incremental Change with HR1) | **Status Quo**<br>(Counts) | **Expected**<br>(Incremental Change with HR1) | **Status Quo**<br>(Counts) | **Expected**<br>(Incremental Change with HR1) |
|---|---|---|---|---|---|---|
| Population Size at Start | **n = 95,827** |  | **n = 78,150** |  | **n = 1,939,088** |  |
| Population Losing Medicaid at Start | **0** | **21,519** | **0** | **11,964** | **0** | **435,451** |
| One Year |  |  |  |  |  |  |
| Weeks on Medicaid<br>(%) | 4,326,762 | -1,192,883<br>(-27.6) | 3,528,621 | -668,878<br>(-19.0) | 87,553,202 | -24,138,300<br>(-27.6) |
| Weeks on MOUD<br>(%) | 1,778,305<br>[1,653,565 – 1,918,470] | -490,276<br>[-455,886 – -528,920]<br>(-27.6) | 810,633<br>[715,258 – 882,845] | -153,662<br>[-135,583 – -167,350]<br>(-19.0) | 49,009,032<br>[45,117,063 – 52,542,084] | -13,511,724<br>[-12,438,713 – -14,485,782]<br>(-27.6) |
| Weeks of Active Use<br>(%) | 2,902,493<br>[2,680,336 – 3,135,734] | +365,188<br>[+354,975 – +364,035]<br>(+12.6) | 2,670,047<br>[2,492,459 – 2,897,648] | +144,561<br>[+138,926 – +149,948]<br>(+5.4) | 50,772,413<br>[47,319,947 – 54,233,541] | +6,010,575<br>[+5,572,337 – +6,457,702]<br>(+11.8) |
| Weeks Incarcerated<br>(%) | 59,653<br>[26,967 – 93,789] | +11,509<br>[3,979 – 19,564]<br>(19.3) | 74,044<br>[33,886 – 106,359] | +3,808<br>[+912 – +6,117]<br>(5.1) | 626,344<br>[212,649 – 1,040,010] | +158,610<br>[+54,513 – +260,650]<br>(+25.3) |
| Nonfatal Overdoses<br>(%) | 6,446<br>[5,531 – 7,850] | +1,126<br>[+696 – +1,370]<br>(+17.5) | 5,757<br>[4,550 – 6,941] | +431<br>[+194 – +722]<br>(+7.5) | 150,357<br>[63,472 – 251,594] | +25,087<br>[+20,500 – +32,081]<br>(+16.7) |
| Fatal Overdoses<br>(%) | 947<br>[852 – 1,115] | +165<br>[+113 – +190]<br>(+17.5) | 846<br>[709 – 980] | +63<br>[+37 – +97]<br>(+7.5) | 22,096<br>[12,468 – 33,834] | +3,687<br>[+3,206 – +4,521]<br>(+16.7) |
| Total Costs<br>(%) | 1,892,242,057<br>[1,834,891,349 – 1,952,696,735] | + 38,935,922<br>[+30,723,229 – +46,684,828]<br>(+2.1) | 1,586,173,844<br>[1,525,674,883 – 1,640,136,360[ | +14,151,146<br>[+8,968,751 – +20,279,841]<br>(+0.9) | 37,095,511,604<br>[34,092,119,133 – 40,060,693,271] | +412,462,016<br>[+32,939,305 – +814,104,913]<br>(+1.1) |
| Five Years |  |  |  |  |  |  |
| Weeks on Medicaid<br>(%) | 16,684,422 | -7,271,294<br>(-43.6) | 13,606,709 | -4,322,331<br>(-31.8) | 337,613,771 | -147,136,589<br>(-43.6) |
| Weeks on MOUD<br>(%) | 6,857,318<br>[6,376,308 – 7,397,810] | -2,988,511<br>[-2,778,880 – -3,224,065]<br>(-43.6) | 3,125,880<br>[2,758,104 – 3,404,336] | -992,973<br>[-876,144 – -1,081,427]<br>(-31.8) | 188,983,655<br>[173,975,837 – 202,607,452] | -82,361,600<br>[-75,820,993 – -88,299,033]<br>(-43.6) |
| Weeks of Active Use<br>(%) | 16,027,667<br>[14,912,099 – 17,151,496] | +2,226,027<br>[+2,218,998 – +2,163,771]<br>(+13.9) | 14,222,596<br>[13,367,166 – 15,326,598] | +934,160<br>[+897,749 – +968,973]<br>(+6.6) | 278,800,547<br>[263,393,391 – 294,287,894] | +36,637,855<br>[+33,966,547 – + 39,363,348]<br>(+13.1) |
| Weeks Incarcerated<br>(%) | 346,021<br>[151,346 – 550,116] | +70,156<br>[+24,256 – +119,251]<br>(+20.3) | 393,199<br>[174,933 – 568,711] | +24,604<br>[+5,895 – +39,531]<br>(+6.3) | 3,789,807<br>[1,289,425 – 6,281,511] | +966,818<br>[+332,288 – +1,588,807]<br>(+25.5) |
| Nonfatal Overdoses<br>(%) | 36,899<br>[30,542 – 44,932] | +6,863<br>[+4,240 – +8,351]<br>(+18.6) | 31,387<br>[23,923 – 39,063] | +2,784<br>[+1,254 – +4,668]<br>(+8.9) | 855,874<br>[402,413 – 1,391,076] | +152,919<br>[+124,956 – +195,550]<br>(+17.9) |
| Fatal Overdoses<br>(%) | 5,423<br>[4,729 – 6,363] | +1,009<br>[+692 – +1,159]<br>(+18.6) | 4,613<br>[3,768 – 5,488] | +409<br>[+241 – +629]<br>(+8.9) | 125,778<br>[75,340 – 187,929] | +22,473<br>[+19,542 – +27,559]<br>(+17.9) |
| Total Costs<br>(%) | 9,622,759,349<br>[9,368,156,800 – 9,890,957,450] | +237,336,465<br>[+187,275,457 – +284,570,428]<br>(+2.5) | 8,016,265,387<br>[7,750,754,661 – 8,254,804,411] | +91,445,595<br>[+57,956,635 – +131,049,611]<br>(+1.1) | 187,188,904,484<br>[173,838,398,981– 200,440,134,848] | +2,514,189,252<br>[+200,783,693 – + 4,962,429,855]<br>(+1.3) |

## Discussion

In this simulation study, we project that Medicaid work requirements will substantially decrease person-time on Medicaid, decrease person-time on MOUD, increase active drug use, increase nonfatal and fatal overdoses, and increase costs. Importantly, while the substance use work requirement exemption mitigates some excess morbidity and mortality, it does not prevent substantial increases in active substance use and overdose death. Even under best case scenarios, overdose deaths may increase on the order of 12% nationwide.

Given recent progress in reversing decades of increasing overdose rates,^27^ these findings suggest that enacting Medicaid work requirements risks losing these hard-fought gains. While the cause of recent decreases in overdose death rates is likely multifactorial,^28,29^ MOUD is associated with lower risk of overdose death^2^ and thus is likely an important contributing factor. We found that the magnitude of increase in overdose deaths was larger in Massachusetts than in Kentucky.^30^ This is likely due to higher baseline rates of MOUD treatment engagement among individuals in Massachusetts compared to Kentucky,^31^ perhaps reflecting the more urban environment and greater overall health care resources in Massachusetts.^32^ These contrasting findings suggest that states that have made significant progress in increasing MOUD initiation and retention in recent years may be hardest hit by work requirements.

The magnitude of the simulated impact on Medicaid person-time is substantial, consistent with existing evidence on the challenges of effective work requirement implementation. For example, in Georgia, prior to the rollout of Medicaid expansion with work requirements, state officials estimated that 345,000 individuals would be eligible, but with 110,000 individuals applying, only 5,500 ultimately enrolled.^7^ The large gap between those eligible for Medicaid coverage and those who can meet work requirements or exemptions is what contributes to our large estimates of person-time lost on Medicaid and MOUD, and resultant health outcomes.

Further, while a stated purpose of Medicaid work requirements is to decrease costs,^6^ our simulation findings suggest that work requirements may paradoxically increase costs from a modified societal perspective. While Medicaid programs will likely see lower spending due to decreased enrollment, those savings for Medicaid are surpassed by increased spending on complications of active drug use and carceral costs, both borne by safety net providers and taxpayers (**Figure 3**). Thus, while Medicaid programs may see lower costs under HR1 due to fewer enrollees, state “free care” pools, departments of corrections, and hospital networks will shoulder more than the burden that Medicaid sheds.^33^

**Figure 3:**
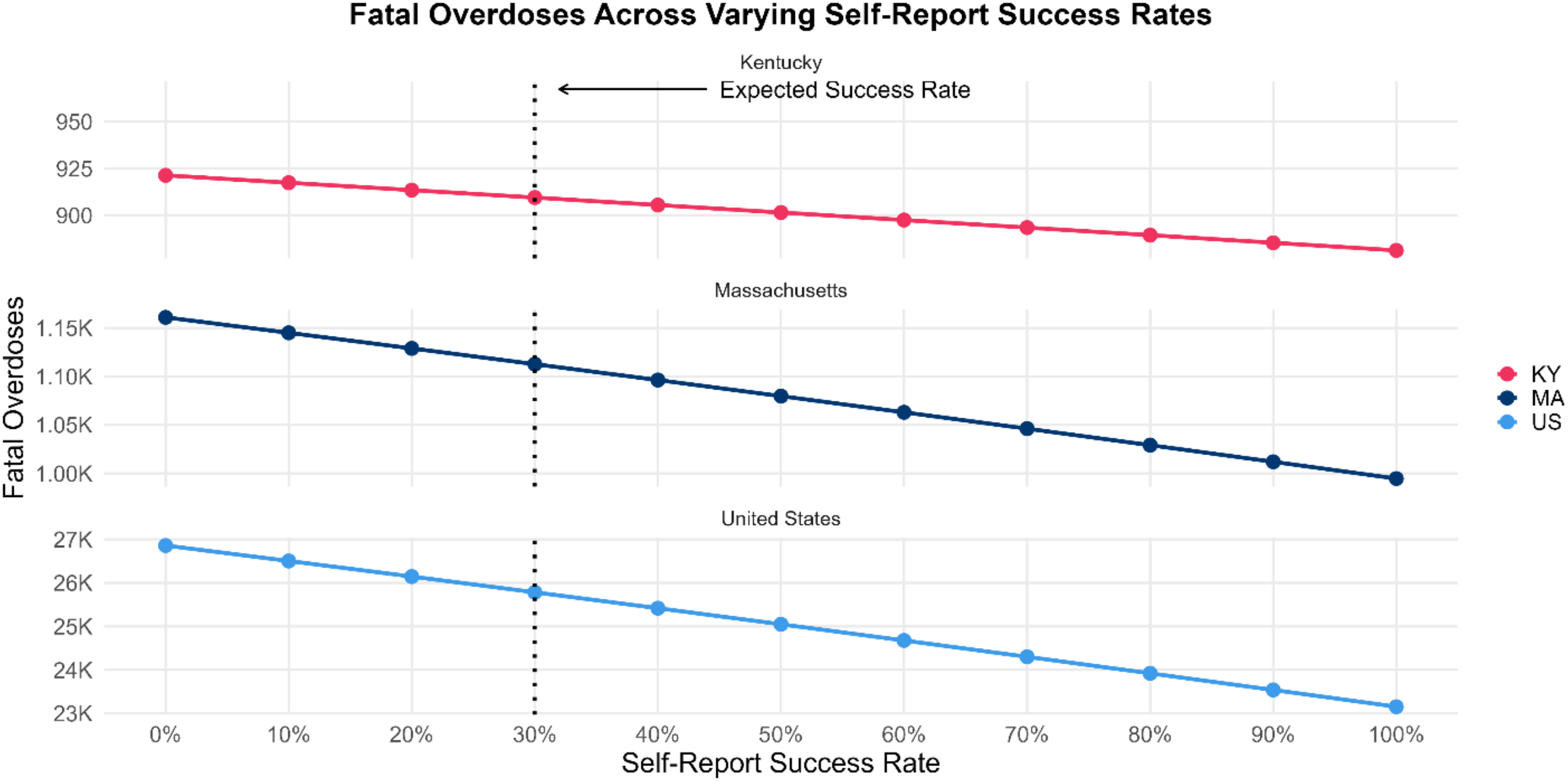
Sensitivity modeling of fatal overdose death estimates under various House Resolution 1 (HR1) Medicaid work requirement exemption eligibility self-report success rates Line graph showing fatal overdoses associated with various rates of self-report of exemption from the work requirement. The expected success rate is 30%, indicated by the vertical dotted line. The blue line represents Massachusetts and the red line indicates Kentucky, both over a 1-year period.

Our findings demonstrate that states can take steps to mitigate mortality and excess spending. Compared to modeled scenarios where states attained high rates of work requirement exemption verification and therefore sustained low coverage loss, scenarios with low rates of exemption verification resulted in substantially more overdose deaths. Enhancing data infrastructure and timeliness of reporting to maximize *ex parte* verifications is an important strategy to minimize coverage losses, but requires states to invest in interoperable data systems. Though details regarding how states can define and apply exemptions are still forthcoming, general principles to minimizing coverage loss include defining the broadest definition of SUD status allowable, applying the longest allowable lookback period for SUD identification (maximum of 5 years in recovery under final rule), and using the medical frailty category for SUD (which we modeled) instead of the more narrow SUD treatment exemption, which would expire when the individual leaves treatment. For those unable to be verified through existing data sources, proactively contacting individuals ahead of redetermination to offer assistance may improve the success rate of work requirement exemption.^33^ When self-attestation is available for enrollees, states should provide regular opportunities for individuals to self-identify and include simple screening questions about medical frailty that do not require individuals to immediately disclose their SUD status.^34^ Additionally, providers should prepare for an influx of documentation to verify work requirement exemptions, and develop best practices to facilitate that documentation. The recently announced, optional, 6-month “hold harmless” period announced by the Centers for Medicare and Medicaid Services was designed to give states longer for work requirement implementation; states should use this time to ensure their systems are reliable and tested prior to disenrolling any individuals from Medicaid.^34^

This analysis is subject to some limitations. First, simulation modeling is a prediction that assumes that without work requirements, trends in outcomes would evolve on the same trajectory, and also may not adequately account for all factors shaping insurance coverage, overdose, and health care costs. Second, our model does not include individual-level projections and cannot assess the differential effect on this policy dependent on a person’s race, ethnicity, age, gender, or other personal characteristics. Third, interim final rule distributed in June has components, such as the stipulation that after five years in recovery an individual may not claim an SUD exemption, that we were not able to include in our model.^35^ Fourth, Importantly, our model did not account for costs associated with the increased burden on providers to document exemption status once or more per year, a component of the interim final rule that will go into effect in 2028. Safety net providers can expect an increased time and cost burden associated with increased documentation requirements.

Finally, we highlight two key assumptions: we assumed that individuals without Medicaid coverage will not be able to get MOUD at all, however, it is possible that some Medicaid recipients will be eligible for another form of insurance to allow MOUD access, or may pay out-of-pocket for MOUD.^36,37^ In our sensitivity analyses in which some individuals were able to maintain MOUD access, increases in overdose deaths were still substantial. We also assumed that employment did not increase, since evaluation in both Georgia and Arkansas suggested that employment did not increase under work requirements.^7,13^

Our simulation indicates that HR1 work requirements are likely to reduce Medicaid enrollment among those with opioid use disorder, decrease access to medications for opioid use disorder, and result in more overdose deaths in the US. The extent to which substance use disorder exemptions can mitigate these harms is largely dependent on state implementation. States that define the exemptions broadly and minimize reporting burdens for enrollees are likely to experience more modest impacts on coverage loss, medication initiation and retention, and overdose deaths.

## Supporting information

CHEERS Checklist

## Data Availability

We will reposit and share model parameters and documentation of parameter development and model code at https://github.com/SyndemicsLab. The model itself is available upon request and discussion with our team

## Acknowledgements

Authors Zwick and Linas had full access to all of the data in the study and take responsibility for the integrity of the data and the accuracy of the data analysis.

*Concept and design:* Chatterjee, Zwick, Linas.

*Acquisition, analysis, or interpretation of data:* Zwick, Linas.

*Drafting of the manuscript:* Chatterjee, Zwick.

*Critical review of the manuscript for important intellectual content:* Chatterjee, Zwick, Vititow, Gordon, Linas.

*Statistical analysis:* Zwick, Linas.

*Obtained funding:* Chatterjee, Linas.

*Administrative, technical, or material support:* Vititow, Linas.

*Supervision:* Linas

## Disclaimer

The content is solely the responsibility of the authors and does not necessarily represent the official views of the National Institutes of Health or the RIZE Foundation.

## Meeting Presentations

Presented at the SGIM Annual Meeting May 6, 2026, the CPDD Annual Meeting June 15, 2026, to the RIZE Foundation on September 30, 2026, and the AMERSA Annual Meeting November 12, 2026.

## Additional Contributions

We would like to acknowledge Dimitri Baptiste, MS, Matthew Carroll, MS, Larsan Czoty, MPH, Kathryn Schmitt, BS, and Michael Wang, BS.

