## Supplemental File for "Estimated Impact of Medicaid Work Requirements on Overdose Deaths and Costs: A Simulation Modeling Study"

**'RESEARCHING EFFECTIVE STRATEGIES TO PREVENT OPIOID DEATH (RESPOND) MODEL**

**PROJECT DOCUMENTATION**

**Supplemental Materials**

### A. Introduction

The growing prevalence of Opioid Use Disorder (OUD) has resulted in an increase in opioid overdoses in the United States. Drug overdose is the leading cause of premature death among Americans under the age of 50 and has increased by more than 2.5 times between 1999 and 2015. Although evidence-based treatments are available for treating OUD, these treatments are under-utilized, thus the impact of opioids on the United States’ population persists.

Researchers and policy makers have made efforts to create feasible action plans for reducing the prevalence of OUD. Unfortunately, most policy makers do not have the evidence needed for informing and implementing system-level change. System-level thinking investigates how systems operate and how they can be modified to produce desired outcomes. At this time, data on system-level interventions for OUD are limited and inconsistent.

In an effort to fill the knowledge gap, simulation modeling can be used to integrate data from multiple sources to translate outcomes from clinical studies to policy-relevant data about population health and cost. By simulating state-level behaviors and practices related to OUD, we can project and evaluate the impact of relevant interventions and policies on public health outcomes and costs, hence informing practice and policy decisions to combat OUD.

The **R**esearching **E**ffective **S**trategies to **P**revent **O**pioid **D**eath (RESPOND) model is a state-transition, cohort-based model that simulates populations with high-risk opioid use in Massachusetts, including the natural history of OUD, movement on and from opioid treatment, and overdose. The model provides outputs and projections that decision-makers can use to evaluate and modify care delivery systems to match their local epidemics and available resources.

Model inputs and parameters are adaptable to users’ needs, namely, to represent heterogeneous populations, different dynamics of the drug overdose epidemic, and the effectiveness of intervention strategies in the prevention of opioid-related harms. The user, for example, can customize among other things, the demographics, time in each cycle, transition probabilities between health statuses and treatment states, and the number of health states included in the model to represent different structures and disease dynamics of the underlying populations.

The Medicaid Coverage Estimation Model is a compartmental model that simulates populations with potential access to Medicaid coverage. The model uses adaptable churn parameters to project person-weeks on and off Medicaid.

### B. Model Structure

#### B.1 Overview

The Medicaid Coverage Estimation Model *(eFigure1)* is a compartmental model that simulates a population with access to Medicaid. The model structure is simple, with two compartments (‘On Medicaid’ and ‘Off Medicaid’). It can represent any population, depending on the size and stratification of the initial population. It operates on a weekly timestep, and individuals can either remain in their current compartment or switch to the other.

RESPOND is a state-transition, cohort-based model that simulates the population living within a jurisdiction and who have high-risk opioid use.^1,2^ Typically, RESPOND simulates the population of a state, but it can also simulate a smaller area, such as a town or rural community, depending on the model parameter values. The model employs a Markov process with a weekly cycle length to accurately reflect population dynamics, clinical progression, and treatment of OUD.

The model structure comprises four main components: 1) population dynamics, 2) natural history of OUD, 3) care delivery, and 4) mortality.

The population dynamics modules simulate the epidemiology and demography of the opioid epidemic. The user can create either an open or a closed cohort simulation. In an open cohort simulation, new population “arrives” to the simulation in every time step such that the total population in the model always reflects the size of the total population with OUD living in that jurisdiction. The arrival rate represents both the development of new OUD and migration into the state among those with existing opioid use. In a closed cohort, no cohort members enter the simulation and the size of the population in the simulation dwindles over time as cohort members die.

The core simulation (e*Figure 2*) of the RESPOND model involves the simulation of the natural history of OUD as a relapsing and remitting disease over a lifetime. RESPOND simulates OUD as a series of transitions between four health states of opioid use: 1) active, non-injection, 2) non-active, non-injection, 3) active injection, and 4) non-active, injection opioid use. In each time-step of the simulation, population fractions move between opioid use states. The definitions of “active” and “injection” opioid use can vary (but must be pre-specified) depending on the users’ needs and available information. In the RESPOND Massachusetts base case, “active” opioid use is defined as any reported use in the previous seven days. “Injection” opioid use reflects any injection in the preceding seven days (a person who is both injecting and using oral opioids would be categorized as “injection” in RESPOND).

The care delivery module (e*Figure* 3*)* of RESPOND simulates OUD treatment and includes four treatment types: 1) outpatient buprenorphine (Bup), 2) outpatient injectable naltrexone (Ntx), 3) outpatient methadone (Mmt) maintenance, and 4) inpatient acute drug detoxification (detox). The model is adaptable to additional intervention types to better reflect local conditions and evolutions in the treatment field. In general, treatment episodes tend to decrease movement into active drug use, increase movement into non-active drug use, and have an independent effect on overdose rates conditional on active drug use. When population disengages from a treatment and is lost to follow-up, those people enter a corresponding “post-treatment state”. The post-treatment state is a fixed interval during which relapse to active drug use is high, tolerance to opioids is lower than before treatment, and the risk of drug overdose among those actively using opioids is higher than it is in the no treatment state. The post-treatment state represents the period of vulnerability and excess overdose observed in real-world settings among patients who have recently relapsed to opioid use after a period of sustained abstinence.

The mortality module simulates both drug-related and competing risks deaths. RESPOND simulates overdose mortality by first simulating overdose incidence as a function of age and type of drug use (injection vs. non-injection use). Next, the model simulates a probability of death conditional on having had an opioid overdose. The model simulates competing causes of death using standardized mortality ratios that are a function of age, sex, and type of opioid use (injection vs. non-injection).

The primary model outputs are: 1) All-cause mortality, 2) Overdose mortality, and 3) Number of people on treatment.

The simulation process is as follows: At simulation start, the model initiates a cohort of people currently living with OUD in the jurisdiction of interest. Based on data from that jurisdiction, the model assigns the current population to a drug use state, as well as a treatment block, such that the simulated population, including the prevalence of OUD treatment, reflects the status quo. Moving forward through simulated time, the sequence of simulation steps is: 1) aging of the population, 2) arrival of new population, 3) transition between OUD drug use states, 4) transitions into and out of treatment, 5) overdose, and 6) death. At the end of this sequence of processes, the model advances simulated time by one cycle (week) and repeats the process. The simulation continues until a time horizon assigned by the user.

Full RESPOND model schematics are available at <https://www.syndemicslab.org/respond>.

Following sections of this document provide details of model parameters for a specific use case of the model that simulates the OUD population of the state of Massachusetts from the end of year 2012-2015 with an open cohort.

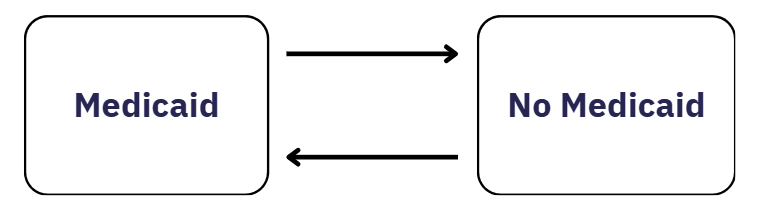

###### eFigure 1. Medicaid Coverage Estimation Model

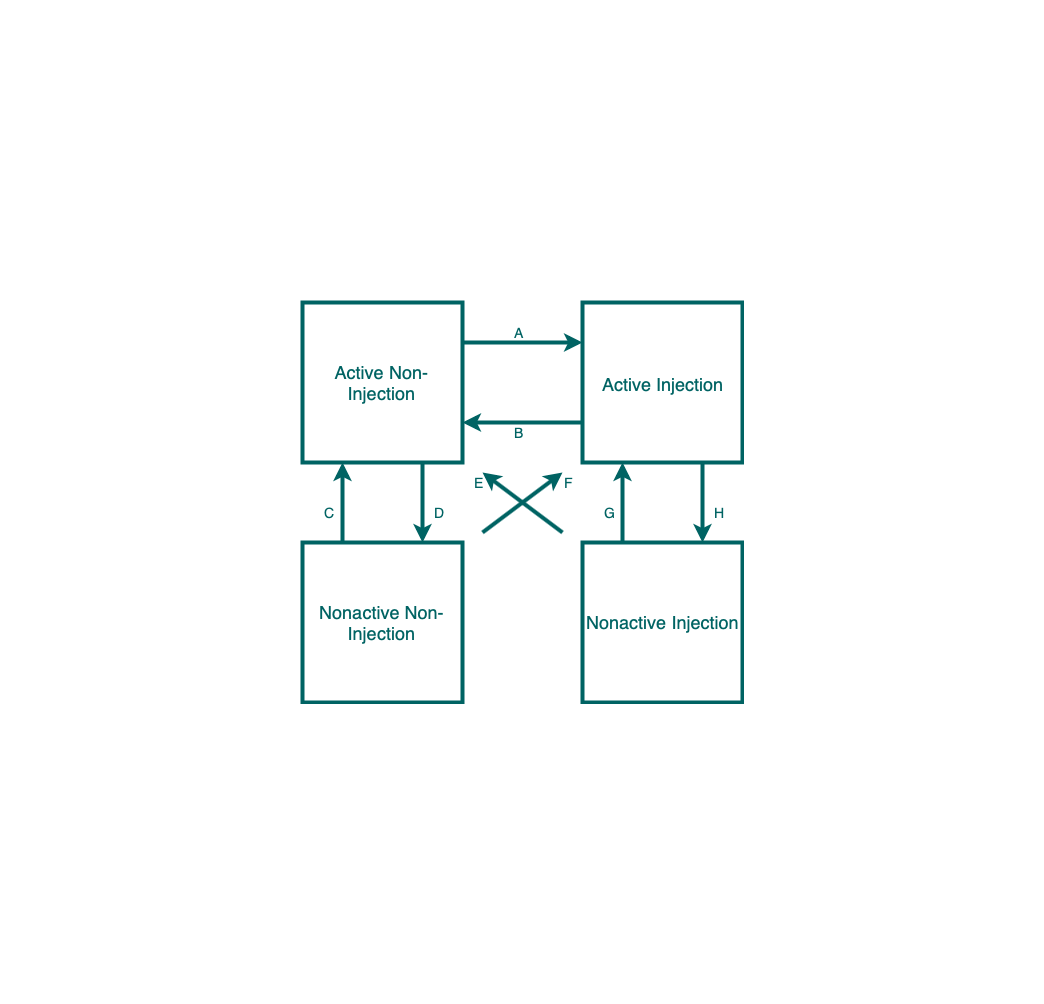

###### eFigure 2. RESPOND Core Simulation

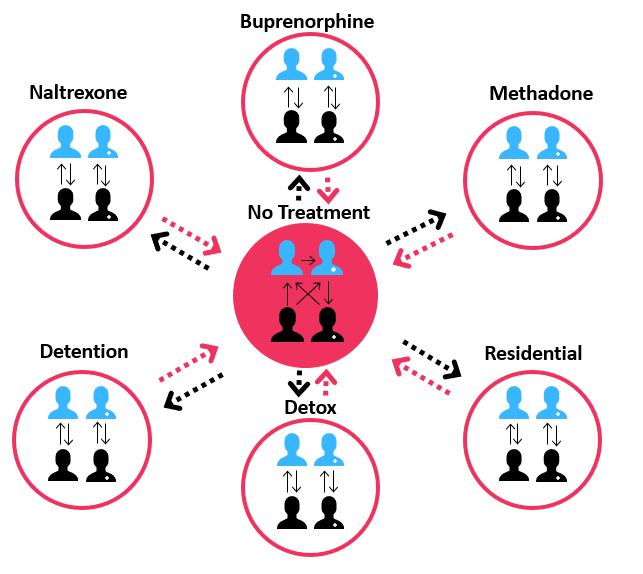

###### eFigure 3. RESPOND’s care delivery module

### C. Model Data and Methodology

#### C.1 Data

##### C.1.1 Massachusetts Public Health Data Repository

The Massachusetts Public Health Data Repository (MA PHD) is a linked longitudinal records dataset that includes administrative records and billing claims from over 15 state agencies.^3^ The spine of the database is the Massachusetts All Payers Claims database, which includes medical billing for all payers in the state. The database links person-level records from vital statistics, the Department of Corrections, Emergency Medical Services, and the Bureau of Substance Addiction Services, such that it is possible to construct longitudinal, person-level trajectories across various treatment episodes, admissions to the hospital, and overdose events. RESPOND uses the MA PHD dataset to estimate parameters such as OUD epidemiology in MA and rates of transition onto treatments assuming the status quo.

##### C.1.2 NIDA Clinical Trial Network Protocols 0051 (CTN)

The National Institute on Drug Abuse administers a large clinical trials network for evaluation of treatments for substance use disorders. The Clinical Trial Network (CTN) 0051 protocol was a head-to-head comparative effectiveness trial of sub-lingual buprenorphine and injectable naltrexone for individuals with OUD who were accessing acute opioid detoxification services. RESPOND uses urine toxicology data from the trial to estimate transitions between substance use states while taking buprenorphine or naltrexone, as well as health care utilization among patients with OUD.^4–6^

##### C.1.3 Medical Literature

In addition to the primary data sources listed above, RESPOND estimates many model parameters from the medical literature. The detailed explanation of model parameters below provides references to the relevant publications.

##### C.1.4 Medicaid and Kaiser Family Foundation Reports

The Medicaid Coverage Estimation Model uses Medicaid and Kaiser Family Foundation reports to structure the analysis and inform parameters governing the initial population and transitions between Medicaid and No Medicaid.^7–11^

#### C.2 Components

##### C.2.1 Medicaid Coverage Estimation Model

###### C.2.1.1 Initial Cohort

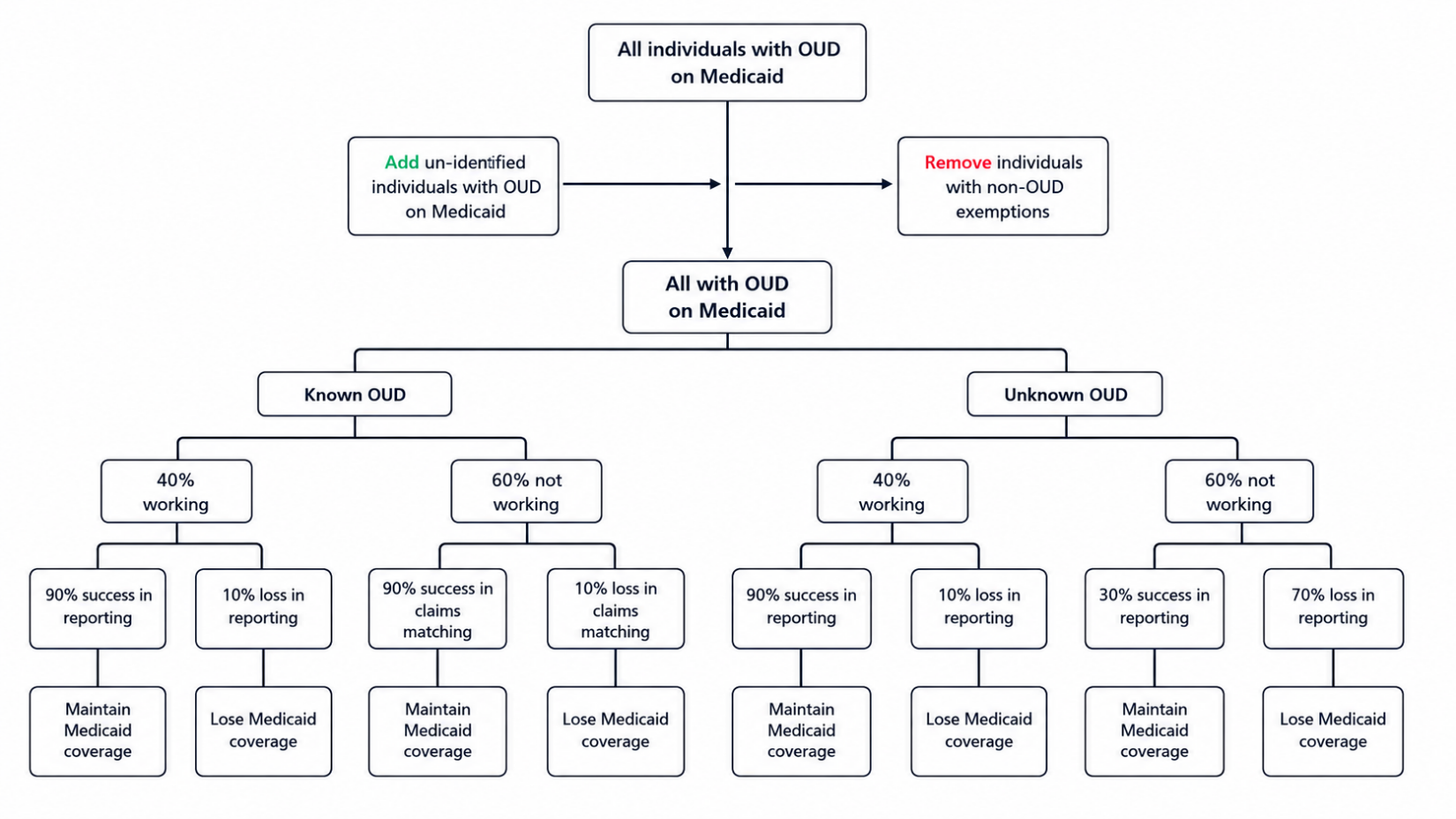

###### eFigure4. Medicaid Coverage Estimation Population Flow

###### eTable 1. Initializing Cohort Parameters

| **Parameter** | **Value - Massachusetts** | | **Value – Kentucky** | **Value – United States** | **Source** |
| --- | --- | --- | --- | --- | --- |
|  | | Base Medicaid OUD Population (Observed) | | | |
| Known OUD on Medicaid | 74,128 | | 79,794 | 1,500,000 | [Medicaid Report](https://oig.hhs.gov/documents/evaluation/3216/OEI-BL-22-00260-Complete%20Report.pdf), Appendix C |
| Proportion of Known OUD on MOUD | 0.82 | | 0.75 | 0.66 | [Medicaid Report](https://oig.hhs.gov/documents/evaluation/3216/OEI-BL-22-00260-Complete%20Report.pdf), Appendix C |
| Residential treatment | 2,872 | | 285 | 29,672 | TEDS-A, 2022 |
| Proportion of Residential treatment also on MOUD | 0.45 | | 0.45 | 0.45 | TEDS-A, 2023  (Residential paper) |
|  | | Eligibility Exclusions | | | |
| Proportion parents/pregnant | 0.02 | | 0.02 | 0.02 | [Medicaid Report](https://oig.hhs.gov/documents/evaluation/3216/OEI-BL-22-00260-Complete%20Report.pdf), Appendix A |
| Proportion below 19 or above 65 | 0.05 | | 0.05 | 0.05 | [Medicaid Report](https://oig.hhs.gov/documents/evaluation/3216/OEI-BL-22-00260-Complete%20Report.pdf), Appendix A |
| Proportion with co-occurring disability | 0.1 | | 0.1 | 0.1 | [Medicaid Report](https://oig.hhs.gov/documents/evaluation/3216/OEI-BL-22-00260-Complete%20Report.pdf), Appendix A |
|  | | Eligible Known OUD Population | | | |
| Final known OUD and Medicaid population subject to work requirements | 61,526 | | 66,229 | 1,245,000 | Calculated |
|  | | Adjusting for Under-Identification of OUD | | | |
| Medicaid OUD prevalence | 4% | | 5% | 4% | [Medicaid Report](https://oig.hhs.gov/documents/evaluation/3216/OEI-BL-22-00260-Complete%20Report.pdf), Appendix C |
| Jurisdiction OUD prevalence | 6.23% | | 5.9% | 6.23% | CRC – MA  CRC – KY |
| Un-Identified OUD and Medicaid population | 34,301 | | 11,921 | 694,088 | Calculated |
|  | | Total OUD Population (Modeled) | | | |
| Final total OUD and Medicaid population subject to work requirements | 95,827 | | 78,150 | 1,939,088 | Calculated |

###### C.2.1.2 Churn

###### eTable 2. Churn Parameters

| **Parameter** | **Value - Massachusetts** | **Value – Kentucky** | **Value – US** | **Source** |
| --- | --- | --- | --- | --- |
|  | Churn, weekly rate per 1,000 people | | | |
| Movement Onto Medicaid (Status Quo, All Weeks) | 7.54  (weekly prob = 0.0075) | 7.54  (weekly prob = 0.0075) | 7.54  (weekly prob = 0.0075) | “An Updated Look at Rates of Churn and Continuous Coverage in Medicaid and CHIP” by MACPAC, October 2021 |
| Movement Onto Medicaid (HR1, Baseline Weeks) | 5.85  (weekly prob = 0.0058) | 6.39  (weekly prob = 0.0064) | 5.85  (weekly prob = 0.0058) | “An Updated Look at Rates of Churn and Continuous Coverage in Medicaid and CHIP” by MACPAC, October 2021 |
| Movement Off of Medicaid (Status Quo, All Weeks; HR1, Baseline Weeks) | 6.22  (weekly prob = 0.0062) | 6.22  (weekly prob = 0.0062) | 6.22  (weekly prob = 0.0062) | “An Updated Look at Rates of Churn and Continuous Coverage in Medicaid and CHIP” by MACPAC, October 2021 |
| Movement Off of Medicaid (HR1, Event Weeks) | 254.33  (weekly prob = 0.2246) | 166.15  (weekly prob = 0.1531) | 254.33  (weekly prob = 0.2246) | Calculated |

##### C.2.2 RESPOND Model

###### C.2.2.1 Population Dynamics

###### C.2.2.1.1 Initial Cohort

To simulate the demography and OUD epidemiology in the underlying population, RESPOND requires the initial cohort to be specified as follows: 1) age and sex distributions of people with OUD, 2) proportion of people beginning in each drug-use state, and 3) proportion of people within each treatment episode.

###### Structural Assumptions:

- No population begins the simulation in a post-treatment block.
- RESPOND does not characterize the population by race or ethnicity.

Methodological Notes:

eTable 3 presents the key parameters related to cohort initialization.

First, we took the estimates of the population of OUD between 2013 and 2015 from a age, sex, and county stratified capture-recapture analyses using the Massachusetts Public Health Data Warehouse (MA PHD).^12^ The capture-recapture approach provides a method to estimate the total population with high-risk opioid use in a given calendar year, including those who have not been identified as being an opioid user and do not appear in medical claims or prevalence surveys. The previous work provides estimates for year 2012, however, as it has been noted in the paper, the data sources used before 2013 were not complete. Hence, we used data in the years with more comprehensive data sources to predict the data in 2012 which has fewer data sources.

Second, we obtained the age and sex stratified counts for alive OUD population at the end of each year by subtracting death with opioid overdose involved from the estimated total size.

Then, we applied a Negative Binomial regression on the alive counts to predict the counts in the end of 2012, with age, sex and calendar years being the covariates. An interaction of Age groups and sex was applied in the model. We treated this predicted count as the alive population size in the end of year 2012 and assumed that it constructs the initial cohort beginning in year 2013. To further identify the number of OUD in no treatment, as well as in treatment, at the beginning in year 2013, we identified OUD as we did in the capture-recapture and then counted the number of OUD in treatment ($N_{0}$) in January 2013. The remaining population size is called “the number of OUD in no treatment”($T_{0}$).

###### eTable 3. Initializing Cohort Parameters

| Parameter | Value | Method | Years | Stratification | Time Varying | Source |
| --- | --- | --- | --- | --- | --- | --- |
| Population size, n |  |  |  |  | Yes | MA PHD analysis update to  Barocas et al. ^12^ |
| Population of high-risk opioid use |  | | | | | |
| Total ($\hat{\mathbf{N}}$_OUD,t_) |  | Capture recapture | 2013-2015 | Age (3 groups^*^) & Sex | Yes | MA PHD analysis update to  Barocas et al. ^12^ |
| By age-group |  | Observed | 2012-2015 | Age (18 groups^**^) & Sex | Yes | US Census 2010 |
| Proportion with injection drug use | 25.09% | Observed | 2013 | Age (3 groups^*^) & Sex | No | NSDUH |
| Proportion non-actively using | 9% | Estimated |  |  | No | CDC ^13^  Cedarbaum et al ^14^ |
| Abbreviations:  - MA DPH: Massachusetts Department of Public Health data  - NSDUH: National Survey on Drug Use and Health  ^*^ 3 age groups: 10 – 24, 25 – 44, 45 – 99  ^**^ 18 age groups: 5-year age-groups from 10-99 | | | | | | |

###### C.2.2.1.2 Aging

RESPOND simulates discrete time steps (rather than continuous time) and categorical age groups or “brackets” over the lifetime. The user can define the bounds of age groups to match the structure of the underlying population. Aging occurs as the population progresses to the next age group after a number of cycles that is determined by the size of the age brackets. The model employs a half-cycle correction and aging occurs in discrete steps, namely only at multiples of the age group size.

Structural Assumptions:

- The entire population of the last age bracket (95 to 100-year-olds) is removed from the simulation at each aging cycle and replaced by the population from the previous age bracket.

###### C.2.2.1.3 Entering Cohort (New OUD Arrivals)

RESPOND can simulate either an open cohort (meaning that new individuals arrive to the population over the course of the simulation), or a closed cohort. Here we consider a **closed** cohort simulation of OUD population in state of Massachusetts. This means that there are no new entries to the population.

###### C.2.2.2 Natural History of OUD

RESPOND simulates opioid use as a series of transitions through four opioid use health states: 1) Non-Active and 2) Active non-injection use, as well as 3) Non-Active and 4) Active injection use (eFigure2). Throughout the simulation, there is a multi-directional movement between OUD states.

Transitions between drug use compartments impact four important outcomes: 1) risk of overdose, 2) risk of death from competing causes, 3) health care utilization (cost), and 4) quality of life.

The primary sources of data for substance use transitions are studies from the medical literature.

Structural Assumptions:

- OUD is a remitting and relapsing process over a lifetime. There is no health state of OUD cure or permanent recovery.
- Transitions between OUD health states are not time updated.

Methodological Notes:

**eTable 4** presents the key parameters related to OUD transitions for no treatment.

- All Confidence Intervals (CIs) are 95%, namely calculated at α=5% level of significance.
- CIs for proportions p_E_, p_F_, p_B_, p_H_, and p_D_ are calculated using the normal approximation to binomial proportions.
- CIs for rates R_A_, R_C_, and R_D_ are provided from the manuscript and calculated assuming Poisson distribution.
- Weekly rates and proportions, calculated from the respective overall estimates, are converted to weekly transition probabilities as indicated in the “Method” column in **eTable 3**.

###### eTable 4. No-Treatment and Post-Treatment: OUD Transition Parameters

| Parameter | Description | Value | Method | Source |
| --- | --- | --- | --- | --- |
| No Treatment ($\boldsymbol{\rho}_{\boldsymbol{N}}$) | | | | |
| R_A_ | Rate of active non-injection to active injection | 4.6 per 100 PY  (3.0 , 6.6) |  | Neaigus, A., et al. ^15^ |
| P_A_ | Probability of active non-injection to active injection | 0.000884  (0.000577 , 0.001268) | Calculated from R_A_:  P_A_= 1-exp{R_A_/52} |  |
| R_C_ | Rate of non-active non-injection to active non-injection | 16 per 100 PY  (12.0 , 20.5) |  |  |
| R_G_ | Rate of non-active injection to active injection |  |  |  |
| P_C_ | Probability of non-active non-injection to active non-injection | 0.00307  (0.00230 , 0.00393) | Calculated from Rate(R_C_):  P= 1-exp{R_C_/52} |  |
| P_G_ | Probability of non-active injection to active injection |  |  |  |
| p_B_ | Proportion of active injection to active non-injection | 0.34 |  | Shah, N.G., et al. ^16^ |
| P_B_ | Probability of active injection to active non-injection | 0.00067  (0.00054 , 0.0008) | Calculated from p_B_:  1-exp(x)  where  x = ln(1-p_B_)/(12*52) |  |
| p_E_ | Proportion of non-active injection to active non-injection | 0.13 |  |  |
| p_F_ | Proportion of non-active non-injection to active injection |  |  |  |
| P_E_ | Probability of non-active injection to active non-injection | 0.000223  (0.000115 , 0.00034) | Calculated from p_E_:  1-exp(x)  where  x = ln(1-p_E_)/(12*52) |  |
| P_F_ | Probability of non-active non-injection to active injection |  |  |  |
| p_D_ | Proportion of active non-injection to non-active non-injection | 0.03  (0.0175 , 0.0425) |  | Nosyk, B., et al. ^17^ |
| p_H_ | Proportion of active injection to non-active injection |  |  |  |
| P_D_ | Probability of active non-injection to non-active non-injection | 0.00058  (0.00032 , 0.00085) | Calculated from p_D_:  1-exp(x)  where  x = ln(1-p_D_)/(52) |  |
| P_H_ | Probability of active injection to non-active injection |  |  |  |
| Post-Treatment ($\boldsymbol{\rho}_{\boldsymbol{P}}$) | | | | |
| P_A_, P_B_, P_D_, P_E_, P_F_, P_H_, | Same estimates with no-treatment. |  |  |  |
| p^*^_C_ | Proportion of non-active non-injection to active non-injection | 0.65 | CIs are calculated using the normal approximation to binomial proportions. | Bailey et al. ^18^ |
| p^*^_G_ | Proportion of non-active injection to active injection |  |  |  |
| P_C_ | Probability of non-active non-injection to active non-injection | 0.2308 | Calculated from p:  1-exp(x)  where  x = ln(1-p)/4 |  |
| P_G_ | Probability of non-active injection to active injection |  |  |  |
| - p^*^_C_ and p^*^_G_ indicate the percentage of people relapsed within a month of discharge (after inpatient detoxification). - The denominators for calculating weekly probabilities depend on whether the respective available proportion or rate estimates are yearly or monthly. | | | | |

###### C.2.2.3 Care Delivery

RESPOND models OUD while engaged with treatment using the same 4-state opioid use simulation that it uses to model OUD without treatment. The 4-state OUD simulation is embedded within all treatment episodes (blocks), such that individuals may both remain engaged with treatment, but also experience periods of drug use relapse. Each treatment type has its own bi-directional transition probabilities between active and non-active use. The net movement between active and non-active use while engaged with treatment favors movement to non-active use over time.

RESPOND simulates treatment using the following parameters:

1. Probability of movement onto treatment from no treatment
2. Treatment initiation effect – the probability of ceasing active opioid use immediately after initiating treatment
3. Bi-directional movements between active and non-active opioid use while engaged with treatment
4. Probability of loss to follow-up

The population that is lost to follow-up (disengages from care) must pass through a “post-treatment period” before rejoining the simulation of OUD. The post-treatment period is a four-week time, immediately following discontinuation of a treatment, during which the risk of relapse to drug use is high, as is the risk of overdose. Population that survives the post-treatment period transitions back to the simulation of OUD without treatment.

###### C.2.2.3.1 Movement From No-Treatment to Treatment Episodes

Structural Assumptions:

- Only population in active opioid use states seeks OUD treatment. Population that is not currently using opioids does not seek treatment.

The main source of data to inform the probability of transition from no treatment to a treatment episode is the MA PHD.

Methodological Notes:

Let $\lambda_{NT}$ denotes the weekly transition rates from no-treatment to treatment. Then, weekly transition probability from no-treatment to treatment is calculated from $\lambda_{NT}$ as:

${\hat{\mathbf{P}}}_{\boldsymbol{NoTrt \to Trt . T}}$ **=** 1- exp $\left\{ {-\lambda}_{NT} \right\}$	(2)

Where $\lambda_{NT}= \frac{{\hat{\mathbf{N}}}_{\mathbf{Obs}, \mathbf{NoTrt} \to\mathbf{Trt} . \mathbf{T}}}{{\hat{\mathbf{N}}}_{\mathbf{Total}, \mathbf{NoTrt} \to\mathbf{Trt} . \mathbf{T}}} \times\frac{1}{4}$.

Here $\hat{N}_{Obs, NoTrt \to Trt . T}$ : the observed number of people with OUD who transitioned from no-treatment to treatment $T$in January 2013

$\hat{N}_{Total, NoTrt \to Trt . T}$ : the total number of people with OUD “*at risk*” of transitioning from no-treatment to treatment T in January 2013

The weekly transition probability $\hat{P}_{NoTrt \to Trt . T}$ is estimated using data from the MA PHD repository, and is stratified by age (16 groups: 5-year age-groups from 10-85, and >85years old), sex, and treatment (T= Detox, Mmt, Ntx, and Bup) (**eTable5**).^3^

###### eTable 5. Weekly Transition Probabilities From No-Treatment to Treatment

| **Age** | **Sex** | **Transition to Treatment** | | | |
| --- | --- | --- | --- | --- | --- |
|  |  | **Detox*** | **Methadone** | **Naltrexone** | **Buprenorphine** |
|  |  | ${\hat{\mathbf{P}}}_{\mathbf{NoTrt} \to\mathbf{Trt} . \mathbf{T}}=1-e^{-\tilde{\lambda}_{ND}}$ | ${\hat{\mathbf{P}}}_{\mathbf{NoTrt} \to\mathbf{Trt} . \mathbf{T}}=1-e^{-\lambda_{NM}}$ | ${\hat{\mathbf{P}}}_{\mathbf{NoTrt} \to\mathbf{Trt} . \mathbf{T}}=1-e^{-\lambda_{NX}}$ | ${\hat{\mathbf{P}}}_{\mathbf{NoTrt} \to\mathbf{Trt} . \mathbf{T}}=1-e^{-\lambda_{NB}}$ |
| 10-14 | Male | 0.0037 | 0.0037 | 0.0037 | 0.0037 |
| 10-14 | Female | 0.0064 | 0.0064 | 0.0064 | 0.0064 |
| 15-19 | Male | 0.0027 | 0.0004 | 0.0016 | 0.0023 |
| 15-19 | Female | 0.0027 | 0.0005 | 0.0016 | 0.0027 |
| 20-24 | Male | 0.0054 | 0.0009 | 0.0012 | 0.0051 |
| 20-24 | Female | 0.005 | 0.0016 | 0.001 | 0.0057 |
| 25-29 | Male | 0.0056 | 0.0016 | 0.0007 | 0.0062 |
| 25-29 | Female | 0.0042 | 0.0028 | 0.0007 | 0.0065 |
| 30-34 | Male | 0.0053 | 0.002 | 0.0006 | 0.0068 |
| 30-34 | Female | 0.0035 | 0.0027 | 0.0006 | 0.0071 |
| 35-39 | Male | 0.0049 | 0.0018 | 0.0007 | 0.0068 |
| 35-39 | Female | 0.003 | 0.0021 | 0.0008 | 0.0066 |
| 40-44 | Male | 0.0046 | 0.0017 | 0.0006 | 0.0061 |
| 40-44 | Female | 0.0027 | 0.0021 | 0.0005 | 0.0057 |
| 45-49 | Male | 0.0038 | 0.0017 | 0.0005 | 0.0052 |
| 45-49 | Female | 0.0021 | 0.0015 | 0.0005 | 0.0051 |
| 50-54 | Male | 0.0032 | 0.0012 | 0.0005 | 0.0051 |
| 50-54 | Female | 0.0016 | 0.0013 | 0.0005 | 0.0048 |
| 55-59 | Male | 0.0025 | 0.0013 | 0.0004 | 0.0048 |
| 55-59 | Female | 0.001 | 0.0013 | 0.0007 | 0.0044 |
| 60-64 | Male | 0.0018 | 0.0018 | 0.0004 | 0.0044 |
| 60-64 | Female | 0.0012 | 0.0009 | 0.0003 | 0.004 |
| 65-69 | Male | 0.0014 | 0.0014 | 0.0005 | 0.0037 |
| 65-69 | Female | 0.0011 | 0.0005 | 0.0005 | 0.0038 |
| 70-74 | Male | 0.001 | 0.001 | 0.001 | 0.0031 |
| 70-74 | Female | 0.0009 | 0.0009 | 0.0009 | 0.0045 |
| 75-79 | Male | 0.002 | 0.002 | 0.002 | 0.0039 |
| 75-79 | Female | 0.0013 | 0.0013 | 0.0013 | 0.0053 |
| 80-84 | Male | 0.0062 | 0.0031 | 0.0031 | 0.0062 |
| 80-84 | Female | 0.0026 | 0.0013 | 0.0013 | 0.0065 |
| 85-99 | Male | 0.0035 | 0.0035 | 0.0035 | 0.0069 |
| 85-99 | Female | 0.0011 | 0.0011 | 0.0011 | 0.0057 |
| * Detox transition probabilities listed here needed to be calibrated to match observed (from MA PHD) detox admissions each year from 2013-2015. We calibrated time varying multipliers $\boldsymbol{\eta}\mathbf{(}\boldsymbol{t}\mathbf{)}$on approximate rates $\tilde{\lambda}_{ND}$ to obtain accurate estimates for detox transition rates $\lambda_{ND}(t)$ where $t=2013, 2014, 2015$. In other words, $\lambda_{ND}(t)$ are calculated as $\lambda_{ND}\left( t \right)= \tilde{\lambda}_{ND}\times\boldsymbol{\eta}\mathbf{(}\boldsymbol{t}\mathbf{)}$. | | | | | |

###### C.2.2.3.2 Treatment Initiation Effect

When population begins a treatment for OUD, for example out-patient buprenorphine, a portion of the population immediately transitions from active to non-active use. Following that initial “treatment initiation effect” there is bidirectional movement between active and nonactive use states, even while engaged with treatment. The main source of data for the treatment initiation effect and for substance use transitions while engaged with buprenorphine, naltrexone, or methadone is the NIDA CTN urine toxicology data. The CTN trials collected routine periodic urine toxicology from all participants. While the published clinical trials results censored participants at the first relapse to drug use (the primary outcome of that trial), the trials continued to collect data from patients who experienced a relapse, such that the database includes longitudinal urine toxicology from patients who relapsed to active use, as well as some who remitted back to non-active use over the course of the trial. We analyzed those data in an “as treated” manner, such that RESPOND estimates realistic movements between active and non-active drug use states among people who are taking a medication. Note that relapsing to active drug use is not the same thing as loss to follow-up from treatment (see below).

###### Methodological Notes:

Upon entering treatment, a proportion of the population immediately transitions from active to non-active opioid use. This proportion $\hat{p}$_Init_ActNonAct_ is stratified by treatment episode as follows:

- buprenorphine (Bup): 0.74, based on the proportion of observed negative (non-active) urine samples at week 1
- naltrexone (Ntx): 0.90, based on the proportion of observed negative urine samples at week 5
- methadone (Mmt): 0.57, based on the proportion of observed negative urine samples at week 5

We assume a binomial distribution and we use the Wald’s method to calculate 95% CIs for the proportion $\hat{p}$_ActNonAct_ representing the block initiation effect.

###### eTable 6. Block Initiation Effects Parameters: Weekly Transition Probabilities Modeling Movement Between OUD States When Movement Between Treatment States Occurs

| **Initial OUD state** | **Transition to** | | | |
| --- | --- | --- | --- | --- |
|  | **Treatment (**$\boldsymbol{\gamma}_{\boldsymbol{T}}$**)** | | | **Post-treatment^*^ (**$\boldsymbol{\gamma}_{\boldsymbol{P}}$**)** |
|  | **Bup** | **Ntx** | **Mmt** |  |
| **Active non-injection** | 0.257(0.204 , 0.309) | 0.103(0.058 , 0.148) | 0.433(0.403 , 0.462) | 1 |
| **Active injection** | 0.257(0.204 , 0.309) | 0.103(0.058 , 0.148) | 0.433(0.403 , 0.462) | 1 |
| **Non-active non-injection** | N/A** | N/A** | N/A** | N/A *** |
| **Non-active injection** | N/A** | N/A** | N/A** | N/A *** |
| ^*^ These estimates are the same for Bup, Ntx, Mmt, and detox.  ** There is no block initiation effect for population that is not currently using opioids, because only population that is currently using opioids seeks care in the model.  *** Calibration parameter. | | | | |

###### C.2.2.3.3 Transitions Between Active and Non-Active Opioid Use While Engaged with Treatment

We estimated Weekly OUD transition probabilities $\hat{p}$_Trt_ActNonAct_ using Multi-State Models.^19^ We fit separate models for each treatment: buprenorphine (Bup), naltrexone (Ntx), and methadone (Mmt), using data from the National Institute of Drug Abuse Clinical Trials Network (NIDA CTN).^4–6^

###### Structural Assumptions:

- Population engaged with treatment may move between active and non-active opioid use, but the population engaged with treatment does not change the route of administration of their opioid use. In other words, population that entered treatment using non-injection opioids will not escalate to injection drug use while still engaged with treatment (Core Simulation within OUD treatment episodes (blocks) – (**eFigure 4**).

Transition probabilities between active and non-active states are the same for both injection and non-injection drug use. This structural assumption is confirmed by the MSM estimates for buprenorphine and methadone models, in which route was included as a model covariate, but was not a significant predictor of transition rates

###### Methodological Notes:

- Each MSM includes age and sex as covariates.
- Age is included as a continuous covariate in the MSM model, thus allowing estimation of the transition probabilities for age bins in which data are not available. We consider five 5 age groups: 10–19, 20–24, 25–34, 35–49, and 50–99 years old.
- OUD transition for Buprenorphine and Methadone: We keep all the weekly MSM estimates of OUD transition probabilities except week 1, which is considered as block initiation.
- OUD transition for Naltrexone: We delete the estimates for the first 4 weeks due to the inaccurate results from detoxification. Week 5 is also excluded from the analysis, as it is considered as block initiation.
- Transition probabilities from non-active to active use are defined as: $\hat{p}$_Trt_NonActAct_ = 1  $\hat{p}$_Trt_ActNonAct_

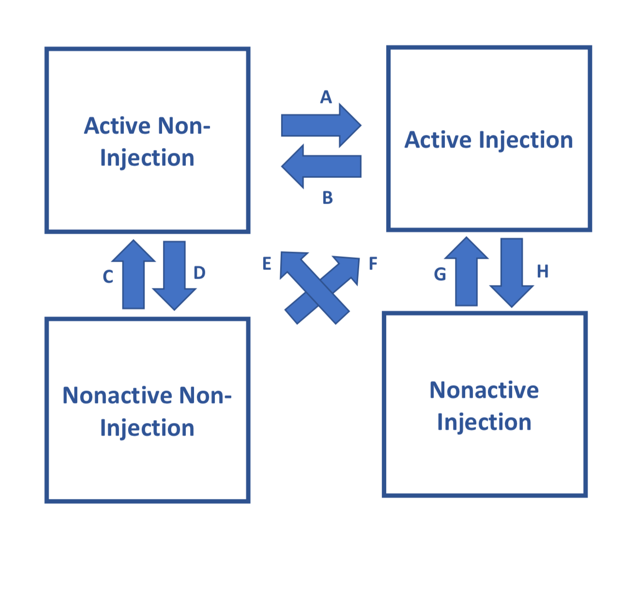

**eFigure 5. Core Simulation Within OUD Treatment Episodes (blocks)**

###### eTable 7. Transition Probabilities Between Active and Non-Active Opioid Use While Engaged with Treatment

| **Age** | **Sex** | **Initial OUD status*** | **Treatment** | | |
| --- | --- | --- | --- | --- | --- |
|  |  |  | **Buprenorphine** | **Naltrexone** | **Methadone** |
| 10-19 | Male | Active | 0.750 | 0.847 | 0.669 |
| 10-19 | Female | Active | 0.746 | 0.711 | 0.692 |
| 10-19 | Male | Nonactive | 0.156 | 0.107 | 0.112 |
| 10-19 | Female | Nonactive | 0.118 | 0.130 | 0.089 |
| 20-24 | Male | Active | 0.738 | 0.832 | 0.678 |
| 20-24 | Female | Active | 0.735 | 0.687 | 0.700 |
| 20-24 | Male | Nonactive | 0.148 | 0.099 | 0.120 |
| 20-24 | Female | Nonactive | 0.112 | 0.119 | 0.095 |
| 25-39 | Male | Active | 0.723 | 0.814 | 0.688 |
| 25-39 | Female | Active | 0.721 | 0.656 | 0.710 |
| 25-39 | Male | Nonactive | 0.139 | 0.090 | 0.128 |
| 25-39 | Female | Nonactive | 0.105 | 0.108 | 0.102 |
| 40-54 | Male | Active | 0.686 | 0.763 | 0.713 |
| 40-54 | Female | Active | 0.683 | 0.573 | 0.732 |
| 40-54 | Male | Nonactive | 0.119 | 0.072 | 0.152 |
| 40-54 | Female | Nonactive | 0.090 | 0.083 | 0.121 |
| 55-99 | Male | Active | 0.628 | 0.673 | 0.746 |
| 55-99 | Female | Active | 0.626 | 0.443 | 0.762 |
| 55-99 | Male | Nonactive | 0.096 | 0.051 | 0.192 |
| 55-99 | Female | Nonactive | 0.072 | 0.056 | 0.154 |
| ***** Probabilities listed here are transition probabilities to “Active” state. For ex: - when initial OUD status is “Active”, probabilities listed here are probabilities of staying in the “Active” state. | | | | | |

###### C.2.2.3.4 Probability of Loss to Follow-Up

In every time step, the population that is engaged with treatment faces a risk of disengaging from care and being lost to follow-up. Loss to follow-up differs from relapse to active drug use while remaining engaged with opioid treatment. The population that disengages with care and is lost to follow-up enters the “post-treatment state,” during which time they have a high rate of relapse to active use and a high rate of overdose among active users. The post-treatment block represents the period immediately following discontinuation of a medication or release from an abstinence-based setting (acute drug detoxification center, residential drug treatment, or jail), when opioid tolerance is low, and the risk of overdose is higher than that of a person who never initiated treatment.

The main source of data for estimating the probability of loss to follow-up is Market Scan, a large insurance claims database containing millions of individuals who have commercial insurance coverage. As a randomized controlled trial, the CTN data cannot provide estimates of retention in care or loss to follow-up in the real world. We have previously published rates of loss to follow-up from buprenorphine and naltrexone treatment.^20^ We therefore turn to Market Scan, which is nationally representative and reflects real-world practice in the U.S.

Structural Assumptions:

- In RESPOND, the only way to transition into a post-treatment episode is from a corresponding treatment episode.
- The “No Treatment” block does not have a post-treatment episode.
- RESPOND also considers the probability of immediate relapse to active opioid use upon being lost to follow-up from treatment:

###### Methodological Notes:

The weekly transition probability from treatment to post-treatment is calculated as:

${\hat{\mathbf{P}}}_{\mathbf{Trt} \to\mathbf{Post}-\mathbf{Trt} . \mathbf{T}}$ = $1-exp(-\lambda_{TP})$	(3)

where

$\lambda_{TP}$= $\frac{-log\{1-(1-p_{T})\}}{t}$	and	$p_{T}$: the retention probability for treatment $T$ reported for the study time-period $t$ in literature.

**eTable 8** presents estimates of the weekly transition probabilities $\hat{P}_{Trt \to Post-Trt . T}$ based on data from Morgan et al., stratified by treatment.^20^

###### eTable 8. Weekly Transition Probabilities from Treatment $\boldsymbol{T}$ to Post-Treatment

| **Treatment** $\boldsymbol{T}$ | $\boldsymbol{p}_{\boldsymbol{T}}$ | **Study time-period** $\boldsymbol{t}$ | $\boldsymbol{\lambda}_{\boldsymbol{TP}}$ | ${\hat{\mathbf{P}}}_{\boldsymbol{Trt \to Post-Trt . T}}$ | **Source** |
| --- | --- | --- | --- | --- | --- |
| **Bup** | 0.1760 | 52 weeks | 0.0334 | 0.0328 | Morgan et al. ^20^ |
| **Naltrexone** | 0.0214 | 52 weeks | 0.0739 | 0.0713 |  |
| **Methadone** | 0.5240 | 20 weeks | 0.0323 | 0.0318 | Strain et al. ^21^ |

###### C.2.2.4 Overdose

Every person who is actively using opioids faces the risk of overdose. The probability of overdose depends on age, sex, and route of drug use (injection vs. non-injection). The simulation has no memory of past overdose events and does not include an elevated risk of repeat overdose after experiencing a first overdose event.

Structural Assumptions:

- Experiencing overdose has no independent impact on current or future opioid use behaviors.
- Only the population that is in an active opioid use state faces the risk of overdose.
- The risk of overdose is different between no-treatment, treatment, and post-treatment episodes.
- The risk of overdose is lower while engaged in treatment compared to not-engaged, even among the population who are actively using drugs while engaged with treatment.

Methodological Notes:

Counts of overdose are a target for model calibration. **eTable 9** provides the empirically observed overdose fatalities from MA PHD.

###### eTable 9. Empirically Observed Opioid Overdoses in MA

| **Year** | **Age** | **Sex** | **Total number of people with opioid overdose** | **Number of fatal opioid overdose** | **Number of people with non-fatal overdose** | **Total overdoses** |
| --- | --- | --- | --- | --- | --- | --- |
| 2013 | 10-19 | Male | 88 | 7 | 86 | 89 |
| 2013 | 10-19 | Female | 77 | 1 | 76 | 77 |
| 2013 | 20-24 | Male | 542 | 50 | 507 | 547 |
| 2013 | 20-24 | Female | 346 | 18 | 337 | 350 |
| 2013 | 25-39 | Male | 1929 | 264 | 1746 | 1966 |
| 2013 | 25-39 | Female | 975 | 99 | 899 | 995 |
| 2013 | 40-54 | Male | 1147 | 240 | 966 | 1178 |
| 2013 | 40-54 | Female | 776 | 121 | 673 | 791 |
| 2013 | 55+ | Male | 705 | 70 | 647 | 713 |
| 2013 | 55+ | Female | 630 | 30 | 596 | 631 |
| 2014 | 10-19 | Male | 112 | 13 | 107 | 113 |
| 2014 | 10-19 | Female | 101 | 1 | 101 | 101 |
| 2014 | 20-24 | Male | 823 | 75 | 778 | 833 |
| 2014 | 20-24 | Female | 502 | 33 | 482 | 508 |
| 2014 | 25-39 | Male | 3174 | 421 | 2898 | 3268 |
| 2014 | 25-39 | Female | 1415 | 141 | 1313 | 1443 |
| 2014 | 40-54 | Male | 1607 | 314 | 1368 | 1643 |
| 2014 | 40-54 | Female | 941 | 143 | 816 | 961 |
| 2014 | 55+ | Male | 913 | 105 | 825 | 928 |
| 2014 | 55+ | Female | 754 | 48 | 704 | 756 |
| 2015 | 10-19 | Male | 114 | 16 | 109 | 116 |
| 2015 | 10-19 | Female | 95 | 3 | 93 | 96 |
| 2015 | 20-24 | Male | 800 | 97 | 742 | 827 |
| 2015 | 20-24 | Female | 465 | 37 | 446 | 478 |
| 2015 | 25-39 | Male | 3804 | 545 | 3411 | 3914 |
| 2015 | 25-39 | Female | 1650 | 157 | 1537 | 1686 |
| 2015 | 40-54 | Male | 1863 | 357 | 1594 | 1919 |
| 2015 | 40-54 | Female | 973 | 142 | 871 | 1002 |
| 2015 | 55+ | Male | 1025 | 150 | 913 | 1045 |
| 2015 | 55+ | Female | 821 | 58 | 774 | 828 |

###### C.2.2.4.1 Overall (non-block specific) overdose rates

Yearly rate R_OD,t_ of overdose at time t for people not engaged in treatment is calculated as:

R_OD,t_ = $\frac{N_{OD,t}}{N_{OUD,t}+ \frac{1}{2} \cdot N_{enter,t}}$  1 PY	(4)

for years t= 2013, 2014, 2015, assuming that each person contributes 1 person/year

where

N_OD,t_: number overdose cases at time t

N_OUD,t_: OUD cohort size at time t

N_enter,t_: entering cohort size at time t

Therefore, weekly overall overdose rate from anywhere in the model $o\left( t \right)= \frac{R_{OD,t}}{52}$.

**eTable 10** presents point estimates of the overdose rates by age group, sex, OUD type, and year.

###### eTable 10. Opioid Overdose Rates by Age, Sex, Year, and Type of OUD

| **Age** | **Sex** | **OUD** | **Years*** | | |
| --- | --- | --- | --- | --- | --- |
|  |  |  | **2013** | **2014** | **2015** |
| 10-19 | Male | Active_Noninjection | 0.000112076 | 0.000409791 | 0.000141081 |
| 10-19 | Male | Active_Injection | 0.000674857 | 0.002467526 | 0.000849508 |
| 10-19 | Female | Active_Noninjection | 0.000162217 | 0.000458584 | 0.000417609 |
| 10-19 | Female | Active_Injection | 0.000976778 | 0.002761329 | 0.002514598 |
| 20-24 | Male | Active_Noninjection | 0.001380621 | 0.000974182 | 0.000804356 |
| 20-24 | Male | Active_Injection | 0.008313304 | 0.005865957 | 0.004843369 |
| 20-24 | Female | Active_Noninjection | 0.001557061 | 0.001189503 | 0.000777667 |
| 20-24 | Female | Active_Injection | 0.00937572 | 0.007162497 | 0.004682664 |
| 25-39 | Male | Active_Noninjection | 0.000468337 | 0.000755758 | 0.00072912 |
| 25-39 | Male | Active_Injection | 0.002820052 | 0.004550736 | 0.004390337 |
| 25-39 | Female | Active_Noninjection | 0.00037227 | 0.000421042 | 0.000529921 |
| 25-39 | Female | Active_Injection | 0.002241592 | 0.002535274 | 0.003190876 |
| 40-54 | Male | Active_Noninjection | 0.000310914 | 0.000406988 | 0.000629183 |
| 40-54 | Male | Active_Injection | 0.001872141 | 0.002450645 | 0.003788574 |
| 40-54 | Female | Active_Noninjection | 0.000304432 | 0.000306566 | 0.000557584 |
| 40-54 | Female | Active_Injection | 0.001833113 | 0.001845965 | 0.003357447 |
| 55-99 | Male | Active_Noninjection | 0.000192418 | 0.000282608 | 0.000389897 |
| 55-99 | Male | Active_Injection | 0.001158631 | 0.0017017 | 0.002347731 |
| 55-99 | Female | Active_Noninjection | 0.00020927 | 0.000261909 | 0.000126691 |
| 55-99 | Female | Active_Injection | 0.0012601 | 0.001577063 | 0.000762859 |
| * Overdose rates presented are weekly overall fixed rates $o\left( t \right)$ for each year. | | | | | |

Note that RESPOND model simulations has weekly time cycles. Let $\nu_{B}(t)$ be the overdose rate in a specific block where $B=N, T$ or $P$ for blocks no-treatment, treatment, and post-treatment. Then, weekly overdose probabilities P_OD,B,t_ are calculated from the respective overdose rates as:

P_OD,B,t_ = 1  $e^{-\nu_{B}(t)}$	(5)

where $B=N, T$ or $P$.

###### C.2.2.4.2 No Treatment

Weekly overdose rates in no treatment $\nu_{N}(t)$ were calculated by applying a multiplier $\mathbf{m}_{\mathbf{N}}\boldsymbol{\in}\mathbb{R}^{\mathbf{+}}$ on overall overdose rates $o\left( t \right)$ as $\nu_{N}(t)= o(t)\times\mathbf{m}_{\mathbf{N}}$. There were no data available to inform the rate multiplier $\mathbf{m}_{\mathbf{N}}$. Therefore, we decided to calibrate overdose rate multiplier of no treatment block.

###### C.2.2.4.3 Overdose While on Treatment

The risk of overdose for people engaged in treatment, is derived by applying a multiplier parameter $\mathbf{m}_{\mathbf{T}}$ to the respective no-treatment $\nu_{N}(t)$ estimates. i.e., the weekly overdose rate at time t for treatment $T$ is:

$\nu_{T}(t)=\nu_{N}(t) \times\mathbf{m}_{\mathbf{T}}$	(6)

where $\nu_{N}\left( t \right)$ is the no-treatment overdose rate at time t, and $\mathbf{m}_{\mathbf{T}}$ $\boldsymbol{\in}(0, 1)$..

###### eTable 11. Multipliers of Overdose Rates by Treatment $\boldsymbol{T}$

| **Treatment** $\mathbf{T}$***** | $\mathbf{m}_{\mathbf{T}}$ | **95% CI** | **Source** |
| --- | --- | --- | --- |
| **Buprenorphine** | 0.405 | [0.35 , 0.46] | Morgan et al. ^22^ |
| **Naltrexone** | 0.864 | [0.42, 1.31] injectable |  |
| **Methadone** | 0.752** | Non-parametric uncertainty distribution from bootstrapping of data | Morgan et al. ^22^  Sordo et al. ^23^ |
| ***** We assume no overdoses occur in the detox block. Therefore, overdose rate is zero.  ** $\mathbf{m}_{\mathbf{Meth}}= \mathbf{m}_{\mathbf{Bup}} \times\frac{\boldsymbol{Meth} \boldsymbol{rate}}{\boldsymbol{Bup} \boldsymbol{rate}}= 0.405\times\frac{2.6}{1.4}$ | | | |

###### C.2.2.4.4 Overdose During the Post-Treatment Period

During the post-treatment period, individuals face a risk of overdose higher than that of people who never initiated a treatment. Therefore, we model post-treatment overdose rates $\nu_{P}(t)$ with a multiplier $\mathbf{m}_{\mathbf{P}}$ (greater than 1) applied on no-treatment overdose rates such that $\nu_{P}(t)= \nu_{N}(t)\times\mathbf{m}_{\mathbf{P}}$. There were no data available to inform post-treatment overdose rate multiplier $\mathbf{m}_{\mathbf{P}}$. Therefore, we decided to calibrate overdose rate multiplier of post-treatments.

###### C.2.2.5 Mortality

RESPOND simulates mortality through two independent mechanisms, fatal opioid overdose and non-overdose death.

###### C.2.2.5.1 Fatal Overdose

The population that experiences overdose then faces a probability of death conditional on having had an overdose. This conditional probability of death, given an opioid overdose, is generalizable to all overdose cases and is therefore not stratified by age, sex, or OUD status. The population that survives an overdose does not change substance use as a result of the overdose. The probability of death conditional on having experienced an overdose is a time updated variable, reflecting changes to drug supply over time. Adjusting the conditional probability of overdose death provides a mechanism to reflect the growing penetration of fentanyl in local drug supplies, which is a major dynamic underlying mounting overdose deaths in the US.

The probability $\mathbf{f(t)}$ of fatal overdose at year t is calculated as:

$\mathbf{f(t)}$ = $\frac{N_{FOD,t}}{N_{OD,t}}$	(7)

where N_FOD,t_ is the total number of fatal overdoses, and N_OD,t_ is the total number of all-type overdoses.

**eTable 12. Probabilities of fatal overdose**

| Year t | $\mathbf{f}(\mathbf{t})$ |
| --- | --- |
| 2013 | 0.1248 (0.1161, 0.1338)* |
| 2014 | 0.1251 (0.1179, 0.1324)* |
| 2015 | 0.1346 (0.1275, 0.1417)* |
| * Empirically calculated 95% CI using the Poisson distribution assumption for both counts in numerator and denominator of Eq. ( 7 ) | |

C.2.2.5.2 Competing risks of death (non-overdose mortality)

Competing risks mortality includes deaths from conditions such as infectious endocarditis and sepsis, as well as medical comorbidities that accrue over a lifetime. The general approach to estimating competing risks of death is to apply standardized mortality ratios (SMRs) reflecting elevated mortality among drug users to age-sex stratified actuarial lifetables for the U.S.

**eTable 13** presents weekly death probabilities $P_{NOD}$ calculated from lifetables in National Vital Statistic System after excluding overdoses. (National Center for Health Statistics)

###### eTable 13. Overdose excluded weekly death probabilities derived from lifetables

| **Age** | **Sex** | **Probability of Death** |
| --- | --- | --- |
| 10-14 | Male | 3.23e-06 |
| 10-14 | Female | 2.33e-06 |
| 15-19 | Male | 1.22e-05 |
| 15-19 | Female | 5.32e-06 |
| 20-24 | Male | 2.20e-05 |
| 20-24 | Female | 7.85e-06 |
| 25-29 | Male | 2.43e-05 |
| 25-29 | Female | 1.00e-05 |
| 30-34 | Male | 2.77e-05 |
| 30-34 | Female | 1.41e-05 |
| 35-39 | Male | 3.37e-05 |
| 35-39 | Female | 1.90e-05 |
| 40-44 | Male | 4.50e-05 |
| 40-44 | Female | 2.83e-05 |
| 45-49 | Male | 6.83e-05 |
| 45-49 | Female | 4.41e-05 |
| 50-54 | Male | 0.000113101 |
| 50-54 | Female | 7.06e-05 |
| 55-59 | Male | 0.000173492 |
| 55-59 | Female | 0.000105002 |
| 60-64 | Male | 0.000253182 |
| 60-64 | Female | 0.000149513 |
| 65-69 | Male | 0.000350328 |
| 65-69 | Female | 0.000223448 |
| 70-74 | Male | 0.000535512 |
| 70-74 | Female | 0.000363913 |
| 75-79 | Male | 0.00084698 |
| 75-79 | Female | 0.000601651 |
| 80-84 | Male | 0.001427294 |
| 80-84 | Female | 0.001055789 |
| 85-89 | Male | 0.002907422 |
| 85-89 | Female | 0.002393584 |
| 90-94 | Male | 0.002907422 |
| 90-94 | Female | 0.002393584 |
| 95-99 | Male | 0.002907422 |
| 95-99 | Female | 0.002393584 |

Weekly non-overdose death rates $R_{NOD}$ are calculated as

$R_{NOD}=\ln\left( 1-P_{NOD} \right)\times SMR$	( 8 )

where SMR is calculated as:

SMR = $\frac{N_{D\_other}}{R_{D} \times N_{\mathrm{OUD}}}$	( 9 )

where N_D_other_ is the number of observed deaths not due to opioid overdose, R_D_ is the census death rate, and N_OUD_ is the size of the OUD population based on chapter 55 estimation.

We construct CIs around the SMRs estimates assuming that the N_D_other_ follows a Poisson distribution and using the normal approximation (**eTable 14**).

###### eTable 14. Standardized Mortality Rates (SMRs)

| **Sex** | **OUD type** | **SMRs**  **(95% CIs)** |
| --- | --- | --- |
| Male | Active - Non-injection | 1.79(1.58 , 2.00) |
| Male | Active - Injection | 4.41(3.84 , 4.98) |
| Male | Non-active – Non-injection | 1.83(1.15 , 2.50) |
| Male | Non-active - Injection | 4.59(2.71 , 6.46) |
| Female | Active – Non-injection | 2.31(1.99 , 2.63) |
| Female | Active - Injection | 5.67(4.81 , 6.53) |
| Female | Non-active – Non-injection | 2.30(1.29 , 3.31) |
| Female | Non-active - Injection | 5.62(2.87 , 8.37) |

Finally, we convert weekly non-overdose death rates to probabilities as 1  $e^{-R_{NOD}}$.

###### C.2.2.5.3 Summary of the combined impact of medications for OUD on all-cause mortality in RESPOND

Medications for OUD (MOUD) have two independent effects on mortality that combine to provide synergies in the simulation:

- The population that is engaged with MOUD treatment experiences a net movement toward non-active drug use. Because there is no risk of overdose while not using drugs, MOUD tend to decrease the rate of overdose in the population. In addition, movement out of active drug use states reduces exposure to the high standardized mortality ratios (SMRs) of active drug use and thereby reduce non-overdose mortality as well.
- Among those who are actively using drugs when taking an MOUD, the MOUD has an independent effect on overdose risk, such that even those who are using have lower risk of death than those who are using drugs while not engaged with MOUD treatment

###### C.2.2.6 Parameter Summary

###### eTable 15: Model Parameters

| **Parameter** | **Value (mean)** | **Range** | **Source** |
| --- | --- | --- | --- |
| *Population Demographics and Epidemiology* | | | |
| Mean Age | 40 | 18-64 | [Source](https://donahue.umass.edu/documents/UMDI_V2024_County_Characteristics_Estimates_Report.pdf) for the mean age of MA  Jenny’s CRC paper for the range |
| Proportion with injection drug use at baseline | 0.25 | - | NSDUH |
| Proportion actively using at baseline | 0.9 | - | [CDC Source](https://www.cdc.gov/hiv/pdf/library/reports/surveillance/cdc-hiv-surveillance-special-report-number-24.pdf)  [Cedarbaum et al](https://www.sciencedirect.com/science/article/abs/pii/S0376871615017536) |
| SMR – Injection | 5.07 | 4.41 – 5.67 | PHD  Roncarati et al |
| SMR – Noninjection | 2.05 | 1.79 – 2.30 | PHD  Roncarati et al |
| Movement to MOUD, monthly rate per 1000 people | | | |
| Massachusetts | | | |
| *To Buprenorphine* | 51 | 26 – 109 | Calibration |
| *To Methadone* | 16 | 12 – 22 | Calibration |
| *To Naltrexone* | 14 | 12 – 16 | Calibration |
| Kentucky | | | |
| *To Buprenorphine* | 39 | 32-53 | Calibration |
| *To Methadone* | 6 | 4-7 | Calibration |
| *To Naltrexone* | 9 | 6-13 | Calibration |
| United States | | | |
| *To Buprenorphine* | 28 | 12-42 | Calibration |
| *To Methadone* | 6 | 2-10 | Calibration |
| *To Naltrexone* | 5 | 3-7 | Calibration |
| Proportion retained in MOUD treatment at 6 months | | | |
| *Buprenorphine* | 0.42 | - | [Morgan et al](https://pubmed.ncbi.nlm.nih.gov/28733097/) |
| *Methadone* | 0.43 | - | [Strain et al](https://pubmed.ncbi.nlm.nih.gov/10086434/) |
| *Naltrexone* | 0.15 | - | [Morgan et al](https://pubmed.ncbi.nlm.nih.gov/28733097/) |
| Overdose, monthly rate per 1000 people, active injection | | | |
| Massachusetts | | | |
| *No Treatment* | 43 | 7-38 | Calibration |
| *Buprenorphine* | 26 | 35-48 | Calibration |
| *Methadone* | 16 | 1-38 | Calibration |
| *Naltrexone* | 14 | 3-34 | Calibration |
| *Corrections* | 26 | 9-38 | Calibration |
| Kentucky | | | |
| *No Treatment* | 44 | 37-61 | Calibration |
| *Buprenorphine* | 33 | 10-68 | Calibration |
| *Methadone* | 34 | 7-66 | Calibration |
| *Naltrexone* | 42 | 11-77 | Calibration |
| *Corrections* | 42 | 19-73 | Calibration |
| United States |  |  |  |
| *No Treatment* | 46 | 34-64 | Calibration |
| *Buprenorphine* | 38 | 6-69 | Calibration |
| *Methadone* | 33 | 1-65 | Calibration |
| *Naltrexone* | 43 | 3-82 | Calibration |
| *Corrections* | 43 | 9-78 | Calibration |
| Fatal Overdoses, Proportion of Total Overdoses | | | |
| All Settings | 12.8 | - | PHD |

### D. Costs

##### D.1.1 Healthcare Utilization Costs

Healthcare utilization costs are defined as all non-MOUD-related costs within the healthcare system. Cost data come from Murphy et al., 2018, which used NIDA CTN-0051 data to quantify healthcare utilization costs stratified by age, opioid use status, and treatment setting (including no treatment, buprenorphine, and naltrexone).^24^ Methadone costs were set as equal to buprenorphine costs. Detox was set to $0. Corrections costs are included in the modified societal perspective and use the federal inmate daily cost of incarceration fee.^25^

##### D.1.2 Pharmaceutical Costs

Pharmaceutical costs are the costs of the medication itself (buprenorphine/methadone/naltrexone). These costs come from the Federal Supply Schedule^26^ and are presented in **eTable 15**.

**eTable 16: Pharmaceutical Costs**

**Medication	Weekly Cost**

| Buprenorphine | $48.71 |
| --- | --- |
| Naltrexone | $302.58 |
| Methadone | $4.31 |
| Detox | 0 |

##### D.1.3 Treatment Utilization Costs

Treatment Utilization costs are the cost of the regimen of provider visits and related medical testing necessary for engagement with an MOUD. These costs do not include medication costs. Expert opinion provided the procedures during a standard visit for buprenorphine and for naltrexone, which were then costed using Medicare data.^27,28^ Methadone costs came from the NIDA website.^29^ Detoxification costs came from the NIDA CTN-0051 trial.^24^

**eTable 17: Cost of Naltrexone Treatment for Opioid Use Disorder**

|  | **Non-facility (Nonfac) total** | **Conversion factor** | **Cost- NonFac** | **Annual Cost- Nonfac** | **Weekly Cost- Nonfac** |
| --- | --- | --- | --- | --- | --- |
| **Quarterly MD visit** |  |  |  |  |  |
| **Visit New** |  |  |  |  |  |
| Level 3 [CPT 99203] | 3.05 | 36.0391 | 109.919255 | 54.96 |  |
| Level 4 [CPT 99204] | 4.63 | 36.0391 | 166.861033 | 83.43 |  |
| **Visit Established** |  |  |  |  |  |
| Level 3 [CPT 99213] | 2.09 | 36.0391 | 75.321719 | 112.98 |  |
| Level 4 [CPT 99214] | 3.06 | 36.0391 | 110.279646 | 165.42 |  |
| **Monthly Nurse visit**  [CPT 99211] | 0.64 | 36.0391 | 23.065024 | 184.52 |  |
| **Monthly depot injection** [CPT 96327] |  |  | 16.94 | 203.28 |  |
| **Annual HIV test**  [CPT 86701] |  |  | 9.87 | 9.87 |  |
| **Annual Hepatitis A/B/C test** [CPT 86704, 86706, 86708, 86803, 87340] |  |  | 66.41 | 66.41 |  |
| **Annual syphilis blood test** [CPT 86593] |  |  | 4.89 | 4.89 |  |
| **Annual gonorrhea/ chlamydia test**  [CPT 87491, 87591] |  |  | 77.98 | 77.98 |  |
| **Monthly urine toxicology screen** [CPT 80306] |  |  | 17.14 | 205.68 |  |
|  |  |  | **Total Cost:** | 1169.42 | 24.36296632 |

**eTable 18: Cost of Buprenorphine Treatment for Opioid Use Disorder**

|  | **Non-facility total** | **Conversion factor** | **Cost- NonFac** | **Annual Cost- Nonfac** | **Weekly Cost- NonFac** |
| --- | --- | --- | --- | --- | --- |
| **Monthly MD visit** |  |  |  |  |  |
| **Visit New** |  |  |  |  |  |
| Level 3 [CPT 99203] | 3.05 | 36.0391 | 109.919255 | 54.96 |  |
| Level 4 [CPT 99204] | 4.63 | 36.0391 | 166.861033 | 83.43 |  |
| **Visit Established** |  |  |  |  |  |
| Level 3 [CPT 99213] | 2.09 | 36.0391 | 75.321719 | 414.27 |  |
| Level 4 [CPT 99214] | 3.06 | 36.0391 | 110.279646 | 606.54 |  |
| **Weekly Nurse visit**  [CPT 99211] | 0.64 | 36.0391 | 23.065024 | 922.60 |  |
| **Annual HIV test**  [CPT 86701] |  |  | 00009.87 | 9.87 |  |
| **Annual Hepatitis A/B/C test**  [CPT 86704, 86706, 86708, 86803, 87340] |  |  | 66.41 | 66.41 |  |
| **Annual syphilis blood test** [CPT 86593] |  |  | 00004.89 | 4.89 |  |
| **Annual gonorrhea/ chlamydia test**  [CPT 87491, 87591] |  |  | 77.98 | 77.98 |  |
| **Weekly urine toxicology screen**  [CPT code 80306] |  |  | 00017.14 | 891.28 |  |
|  |  |  | **Total Cost:** | 3132.23 | 65.25476274 |

**eTable 19: Cost of Methadone Treatment for Opioid Use Disorder**

| **Annual Cost** | **Weekly Cost** | **Weekly cost minus medication** | **Source** |
| --- | --- | --- | --- |
| 6552 | 126 | 121.69 | NIDA |

##### D.1.4 Overdose Costs

Overdose costs are the cost of an overdose, including emergency room and inpatient treatment.

Non-fatal overdose costs: Of 2014 overdoses in RI, ~60% went to the ER only and 40% were then inpatient.^30^ Cost for an ER stay was $908 in 2016 dollars, which is $962.48 in 2019 dollars.^24,31^ Total costs (not charges) of all inpatient treatment for OUD was $13,799,794 (in 2019 dollars) which was approximately $9120 per person.^30^ This means for ~60% of all overdoses, the cost was ED only and for 40% of overdoses the cost was inpatient costs. This gives an equation of 0.6*928.48 + 0.4*9120.82. In addition, we add cost of ambulance to everybody, which is an additional $331.10 (converted to 2019 dollars).^32^

**eTable 20: Cost of Nonfatal Overdose**

|  | **Total Visits** | **%** | **Cost** |
| --- | --- | --- | --- |
| ED Visits | 2269 | 0.59994712 | 962.48 |
| Hospital Visits | 1513 | 0.40005288 | 9120.815572 |
| Ambulance | All |  | 331.1 |
| **Total Cost:** | 4557.35 |  |  |

Fatal overdose costs: Using MA PHD data, in 2013-2015 Massachusetts had 29,167 all types of overdoses and 3,756 fatal overdoses. Some of the non-fatal overdoses would likely not have been observed, but this is difficult to account for. To attempt to do this, we used death percentages from Jiang et al to predict how many of the all-types overdose deaths would likely have happened in a hospital setting.^30^ Of 29,167 deaths, we assume 60% (17,500) were observed in the ED and 40% (11,667) inpatient. Jiang et al had a 1.4% fatal OD rate in the ED and 6.2% fatal OD rate inpatient. Using our numbers, this means we could expect 53 fatal overdoses in the ED and 233 inpatient. This leaves 3,470 fatal overdoses unaccounted for (unobserved by the healthcare sector). So- of 3,756 fatal overdoses, 53 are assigned a cost of ED only, 233 are assigned cost of inpatient, and 3,470 are assigned cost of ambulance only (we assume all fatal overdoses, even those dead on ambulance arrival, would incur an ambulance cost) 26. With that in mind, fatal overdose cost comes to $885.97.

**eTable 21: Cost of Fatal Overdose**

|  | **Counts** | **Deaths** | **Percent total fatal OD** | **Cost of fatal OD** | |
| --- | --- | --- | --- | --- | --- |
| Fatal OD (2013-2015) | 3756 | 3756 |  | |  |
| All type opioid OD (2013-2015) | 29167 |  |  | |  |
| ER | 17500.2 | 52.5006 | 0.013977796 | | 962.48 |
| Inpatient | 11666.8 | 233.336 | 0.062123536 | | 9120.82 |
| Unobserved fatal OD |  | 3470.1634 | 0.923898669 | | 331.1 |
| **Total Cost:** |  |  |  | | 885.97 |

### E. Empirical Calibration

##### E.1.1 Calibration Summary

We used an empirical calibration approach, using a Latin-Hypercube Sampling Design, to search the multidimensional parameter space and find parameter values for which simulations from the calibrated RESPOND model are very close to observed historical MA fatal overdoses, the size of the population using opioids (identified by the Massachusetts Public Health Data Warehouse and inflated using a capture-recapture analysis^12^), and counts of admission to medically supervised opioid withdrawal (detox) services. We additionally conducted calibration for the state of Kentucky (KY), using KY population size and targets with MA priors.

The algorithm accepted proposed parameter values with respective model outputs within a 15% uncertainty range for each target (MOUD counts and fatal overdoses). The result of the calibration exercise was a set of approximately 6,000 parameter vectors that provided simulations for historical trends of the outcomes of interest within the prespecified uncertainty ranges. We implemented internal and external validation methods and face validity tests to evaluate the model performance including a series of robustness checks, extreme value analysis and comparison to data sources and published studies not used in the calibration process.

##### E.1.2 Calibration Parameters

###### eTable 22: List of Calibration Parameters of RESPOND

| **Model parameter** | | **Stratification and time dependency** | **Data source** | **Calibration parameter?** |
| --- | --- | --- | --- | --- |
| 1. Entering cohort counts   (3 different parameters for three years) | | - Yearly time varying (i.e., considered fixed per cycle within a single year) | Barocas, 2018 ^12^ | No |
| 2. Entering cohort demographic proportions   (10 parameters each year = 30 altogether) | | - Age-gender stratified - Yearly time varying (i.e., considered fixed per cycle within a single year) | NSDUH dataset from 2013-2015 | No |
| 3. Block transition probabilities | 1. Transitions from no-treatment to treatment blocks: Bup, Ntx, Meth and Detox (i.e., treatment initiation probabilities)   (16*2*4=128 parameters) | - Age-gender stratified - Not stratified by route: injection vs non-injection for active users and non-active users are not allowed to transition to treatment blocks - Stratified by treatment blocks - No time variability | Chapter 55 | No |
|  | 2. Transition probabilities for transitions from a treatment block to its post-treatment episode for Bup, Ntx, and Meth. For detox this probability is fixed at 1.   (3*2=6 parameters) | - Not age-gender stratified - Stratified only by the active/non-active OUD status not by route - Stratified by treatment blocks - No time variability | Morgan, 2018 ^20^ | No |
|  | 3. Transition probabilities for transitions from post-treatment episodes to no-treatment block   (1 parameter) | - Fixed value at 1/4 | Expert opinion | No |
| 4. Block initiation effects (probability of keeping the same OUD state when transitioning to a different block)   (3*2+4*2)=14 parameters | | - Stratified by destination blocks (For Detox, fixed at zero, and no initiation effect in no-treatment block) - When transitioning to MOUD blocks, non-active users keep the same OUD state with probability 1. When transitioning to post-treatment episodes, active users keep the same OUD state with probability 1 - Does not differ by the initial block that someone is transitioning from | Treatment initiation effects are estimated from CTN data.  Bailey, 2013 ^18^ | Yes |
| 5. OUD transition probabilities | 1. OUD transitions in no-treatment block and post-treatment episodes  80 parameters altogether | - Age stratified but not stratified by gender - Stratified by all four OUD states (no transitions allowed between non-active states, from active non-injection to non-active injection, from active injection to non-active non-injection - Not stratified by blocks for post-treatment episodes (i.e., the same values are used in all post-treatment episodes) | Several literature manuscripts. | Yes |
|  | 2. OUD transitions in treatment blocks: Bup, Ntx, and Meth (i.e., treatment efficacy). For Detox, we assume people keep their initial OUD status and therefore, fixed.   60 parameters | - Stratified by both age and gender - Only stratified by active vs non-active OUD states without route - Stratified by blocks and multi-state models are used to estimate the probabilities in each block of MOUDs | CTN data | No |
| 6. All types overdose proportions | 1. All types overdose proportions in no-treatment block and post-treatment episodes of Bup, Ntx, Meth and Detox  Altogether 60 parameters for three years only for no-treatment block + a multiplier.  For post-treatment episodes we have another 60 parameters | - Age-gender stratified - Stratified by route: injection vs non-injection for active users - Yearly time varying (i.e., considered fixed per cycle within a single year) - Not stratified by blocks for post-treatment episodes (i.e., the same values are used in all post-treatment episodes) | Chapter 55 | Yes |
|  | 2. All types overdose proportions in treatment blocks: Bup, Ntx, and Meth, and zero for Detox   3 multipliers for each treatment | - Calculated as a multiplier on the values of no-treatment blocks. Therefore, same stratification and time dependency as no-treatment block. | Several literature manuscripts | Yes |
| 7. Fatal overdose proportions (Calculated condition on overdoses)   Altogether 3 parameters for three years | | - Yearly time varying (i.e., considered fixed per cycle within a single year) | Chapter 55 | No |
| 8. Standard Mortality Ratios (SMR)   8 parameters | | - Stratified by gender and OUD status - Not stratified by block. (i.e., same parameter values are used in all blocks) | Barocas, 2018 ^12^  MA PHD ^3^ | No |

### F. Model Integration

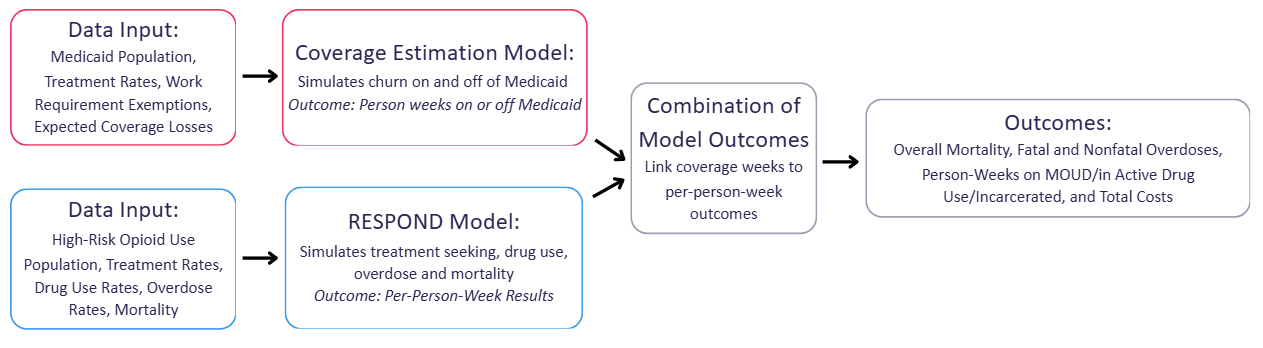

**eFigure6. Structure of Integration of Outcomes from the Medicaid Coverage Model and the RESPOND Model**

### G. Additional Analyses

##### G.1.1 Sensitivity Analyses

The 6000 parameter vectors resulting from the Empirical Calibration represent the empirical multidimensional distribution of the model parameters (only the ones that we attempted to calibrate). The set of these vectors can be viewed as a non-parametric approximation of the true (but unknown) underlying multivariate distribution of the model parameters.

We randomly selected 1000 vectors from this empirical multivariate distribution and ran the ‘Medicaid’ and ‘No Medicaid’ scenarios in the model for each one of these vectors to account for the parameter uncertainty in the calibrated parameters. Therefore, the resulting uncertainty intervals of the simulated outcomes of interest also capture the parameter uncertainty of the RESPOND model. In that sense the analysis we performed for the respective results presented in the main results are indeed a type of probabilistic sensitivity analysis (PSA) where we convey the uncertainty around the calibrated parameters using their respective multivariate empirical distribution resulting from the empirical calibration.

##### G.1.2 Scenario Analyses

Deterministic Sensitivity Analyses (DSAs) were conducted on further parameters that did not vary between parameter sets, including focusing on ranging Medicaid coverage loss and length between re-determination events.

###### G.1.2.1 General Coverage DSA

eTable23a: Massachusetts (52 weeks)

|  | Status Quo | Expected | All High | All Lost | All Low | Claims Only | No Work | Self-Report Only |
| --- | --- | --- | --- | --- | --- | --- | --- | --- |
| Fatal Overdoses | 947  (852 – 1,115) | +165  (+113 – +190) | +102  (+70 – +117) | +600  (+412 – +689) | +226  (+155 – +260) | +214  (+147 – +245) | +228  (+157 – +262) | +414  (+284 – +476) |
| Non-fatal Overdoses | 6,446  (5,531 – 7,850) | +1,126  (+696 – +1,370) | +696  (+430 – +847) | +4,084  (+2,523 – +4,969) | +1,540  (+952 – +1,874) | +1,454  (+898 – +1,769) | +1,555  (+960 – +1,892) | +2,819  (+1,742 – +3,430) |
| Total Cost | 1.89B  (1.83B– 1.95B) | +38.9M  (+30.7M – +46.7M) | +24.1M  (+19.0M – +28.9M) | +141.2M  (+111.4M – +169.3M) | +53.3M  (+42.0M – +63.9M) | +50.3M  (+39.7M – +60.3M) | +53.8M  (+42.4M – +64.5M) | +97.5M  (+76.9M – +116.9M) |
| Weeks on Medicaid | 4,326,762 | -1,192,883 | -737,238 | -4,326,762 | -1,631,850 | -1,540,653 | -1,647,088 | -2,986,887 |

eTable23b: Kentucky (52 weeks)

|  | Status Quo | Expected | All High | All Lost | All Low | Claims Only | No Work | Self-Report Only |
| --- | --- | --- | --- | --- | --- | --- | --- | --- |
| Fatal Overdoses | 846  (709 – 980) | +63  (+37 – +97) | +24  (+14 – +37) | +334  (+197 – +514) | +101  (+60 – +156) | +75  (+44 – +116) | +79  (+47 – +121) | +247  (+146 – +379) |
| Nonfatal Overdoses | 5,757  (4,550 – 6,941) | +431  (+194 – +722) | +164  (+74 – +274) | +2,272  (+1,024 – +3,811) | +688  (+310 – +1,154) | +512  (+231 – +858) | +537  (+242 – +900) | +1,678  (+756 – +2,815) |
| Total Cost | 1.59B  (1.53B – 1.64B) | +14.2M  (+9.0M – +20.3M) | +5.4M  (+3.4M – +7.7M) | +74.7M  (+47.3M – 107.0M) | +22.6M  (+14.3M – +32.4M) | +16.8M  (+10.7M – +24.1M) | +17.6M  (+11.2M – +25.3M) | +55.1M  (+34.9M – +79.0M) |
| Weeks on Medicaid | 3,528,621 | -668,878 | -254,038 | -3,528,621 | -1,068,841 | -794,486 | -833,439 | -2,606,189 |

eTable23b: United States (52 weeks)

|  | Status Quo | Expected | All High | All Lost | All Low | Claims Only | No Work | Self-Report Only |
| --- | --- | --- | --- | --- | --- | --- | --- | --- |
| Fatal Overdoses | 22,096  (12,468 – 33,834) | +3,687  (+3,206 – +4,521) | +2,279  (+1,981 – 2,794) | +13,372  (+11,628 – +16,399) | +5,043  (+4,386 – +6,185) | +4,762  (+4,141 – +5,839) | +5,090  (+4,427 – +6,243) | +9,231  (+8,027 – +11,321) |
| Nonfatal Overdoses | 150,357  (63,472 –251,594) | +25,087  (+20,500 – +32,081) | +15,504  (+ 12,669 – +19,827) | +90,994  (+74,355 – + 116,362) | +34,319  (+28,043 – +43,886) | +32,401  (+26,476 – +41,434) | +34,639  (+28,305 – +44,296) | +62,816  (+51,329 – +80,328) |
| Total Cost | 37.1B  (34.1B – 40.1B) | +412.5M  (+32.9M – +814.1M) | +254.9M  (+203.6M – +503.1M) | +1.5B  (+119.5M – +3.0B) | +564.2M  (+45.1M – 1.1B) | +532.7M  (+42.5M – +1.1B) | +569.5M  (+45.5M – +1.1B) | +1.0B  (+82.5M – +2.0B) |
| Weeks on Medicaid | 87,553,202 | -24,138,300 | -14,918,200 | -87,553,202 | -33,020,929 | -31,175,522 | -33,329,261 | -60,440,463 |

###### G.1.2.2 Self-Report DSA

eTable24a: Massachusetts (52 weeks)

|  | 0%  (Comparison) | 30% | 60% | 90% |
| --- | --- | --- | --- | --- |
| Fatal Overdoses | 1,161  (998 – 1,360) | -48  (-55 – -33) | -98  (-112 – -67) | -149  (-171 – -102) |
| Nonfatal Overdose | 7,890  (6,430 – 9,619) | -328  (-399 – -203) | -666  (-811 – -412) | -1,013  (-1,233 – -626) |
| Total Cost | 1.94B  (1.90B – 1.99B) | -11.3M  (-13.6M – -9.0M) | -23.0M  (-27.6M – -18.2M) | -35.0M  (-42.0M – -27.7M) |
| Weeks on Medicaid | 2,786,110 | +347,770 | +705,919 | +1,073,740 |

eTable24b: Kentucky (52 weeks)

|  | 0%  (Comparison) | 30% | 60% | 90% |
| --- | --- | --- | --- | --- |
| Fatal Overdoses | 921  (753 – 1,096) | -12  (-18 – -7) | -24  (-37 – -14) | -36  (-55 – -21) |
| Nonfatal Overdoses | 6,269  (4,781 – 7,799) | -81  (-136 – -36) | -163  (-273 – -73) | -245  (-412 – -111) |
| Total Cost | 1.60B  (1.55B – 1.65B) | -2.7M  (-3.8M – -1.7M) | -5.3M  (-7.7M – -3.4M) | -8.1M  (-11.6M – -5.1M) |
| Weeks on Medicaid | 2,734,135 | +125,608 | +252,645 | +381,066 |

eTable24c: United States (52 weeks)

|  | 0%  (Comparison) | 30% | 60% | 90% |
| --- | --- | --- | --- | --- |
| Fatal Overdoses | 26,858  (16,608 – 39,673) | -1,075  ( -1,318 – -935) | -2,182  (-2,676 – -1,897) | -3,318  (-4,070 – -2,886) |
| Nonfatal Overdoses | 182,758  (89,948 – 293,027) | -7,314  (-9,353 – -5,976) | -14,846  (-18,985 – -12,131) | -22,581  (-28,877 – -18,452) |
| Total Cost | 37.6B  (35.1B – 40.1B) | -120.2M  (-237.3M – -9.6M) | -244.1M  (-481.8M – -19.5M) | -371.3M  (-732.8M – -29.6M) |
| Weeks on Medicaid | 56,377,680 | +7,037,222 | +14,284,456 | +21,727,412 |

###### G.1.2.3 Medicaid Eligibility Re-Determination DSA

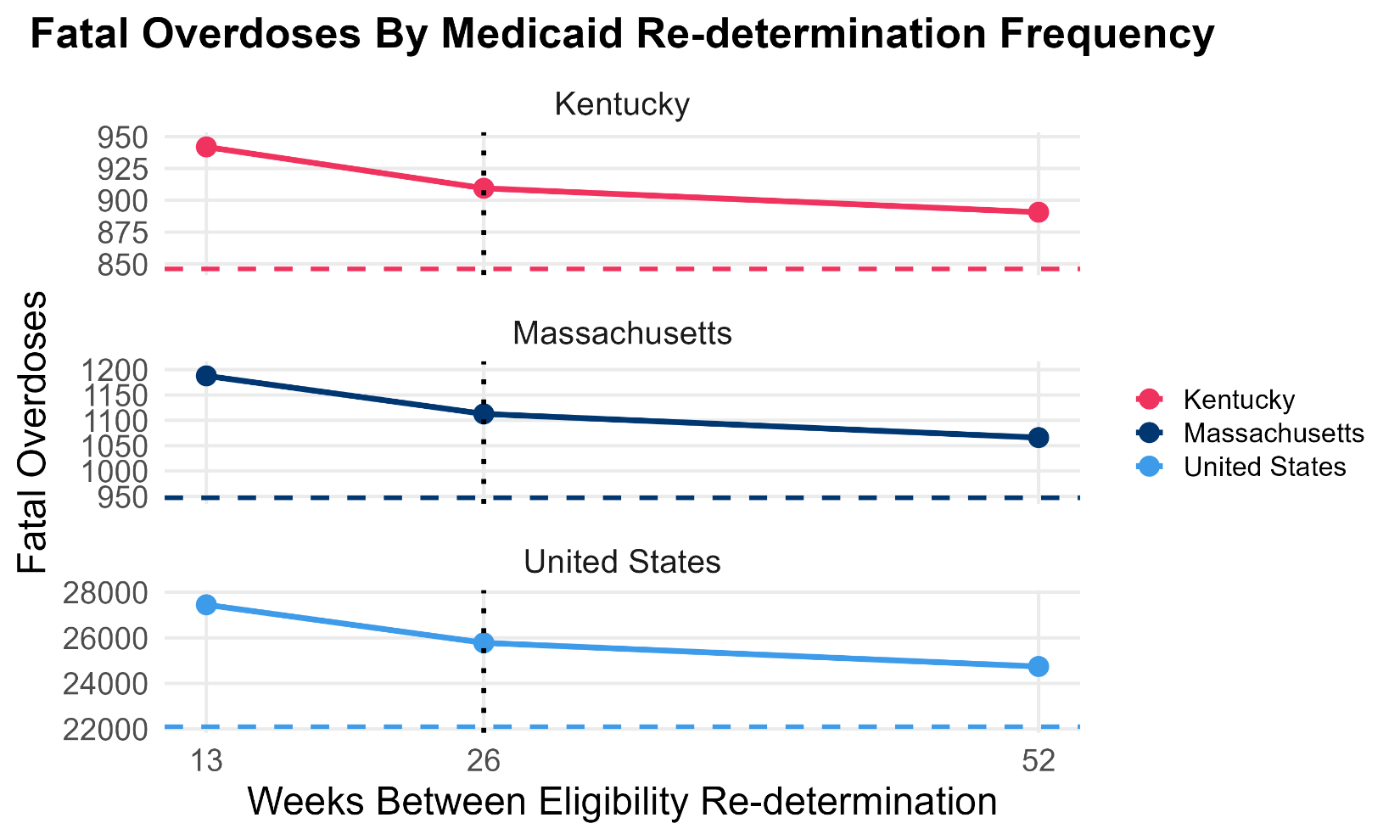

**eFigure7. Fatal Overdoses by Frequency of Eligibility Re-Determination in Massachusetts and Kentucky**

###### G.1.2.4 Alternative Insurance Coverage DSA

eTable 26: 20% of Individuals have Alternative Insurance (One-Year Time Period)

|  | Massachusetts | | Kentucky | | United States | |
| --- | --- | --- | --- | --- | --- | --- |
|  | Status Quo | Expected | Status Quo | Expected | Status Quo | Expected |
| Fatal Overdoses | 929  (839 – 1,094) | +132  (+91 – +152)  +14.2% | 836  (703 – 965) | +51  (+30 – +78)  +6.1% | 21,691  (12,115 – 33,336) | +2,949  (+2,565 – +3,617)  +13.6% |
| Nonfatal Overdoses | 6,322  (5,455 – 7,699) | +901  (+556 – +1,096)  +14.2% | 5,688  (4,519 – 6,825) | +345  (+155 – +578)  +6.1% | 147,597  (61,216 – 248,064) | +20,070  (+16,400 – +25,665)  +13.6% |
| Total Cost | 1.89B  (1.83B – 1.95B) | +31.1M  (+24.6M – +37.3M)  +1.6% | +1.58B  (+1.52B – +1.64B) | +11.3M  (+7.2M – 16.2M)  +0.7% | 37.1B  (34.0B – 40.1B) | +330.0M  (+26.3M – +651.3M)  0.9% |
| Weeks on Medicaid | 4,458,012 | -954,306  -21.4% | 3,635,659 | -535,102  -14.7% | 90,209,071 | -19,310,640  -21.4% |

eTable 27: 12% of Individuals have Alternative Insurance (One-Year Time Period)

|  | Massachusetts | | Kentucky | | United States | |
| --- | --- | --- | --- | --- | --- | --- |
|  | Status Quo | Expected | Status Quo | Expected | Status Quo | Expected |
| Fatal Overdoses | 936  (844 – 1,102) | +146  (+100 – +167)  +15.6% | 840  (705 – 971) | +56  (+33 – +86)  +6.6% | 21,853  (12,256 – 33,535) | +3,244  (+2,821 – +3,979)  +14.8% |
| Nonfatal Overdoses | 6,371  (5,485 – 7,759) | +991  (+612 – +1,206)  +15.6% | 5,716  (4,532 – 6,871) | +379  (+171 – +636)  +6.6% | 148,701  (62,118 – 249,476) | +22,076  (+18,040 – +28,231)  +14.8% |
| Total Cost | 1.89B  (1.83B – 1.95B) | +34.3M  (+27.0M – +41.1M)  +1.8% | 1.58B  (1.52B – 1.64B) | +12.5M  (+7.9M – +17.8M)  +0.8% | 37.1B  (34.0B – 40.1B) | +363.0M  (+29.0M – +716.4M)  +0.9% |
| Weeks on Medicaid | 4,405,512 | -1,049,737  -23.8% | 3,592,844 | -588,613  -16.4% | 89,146,724 | -21,241,704  -23.8% |

eTable 28: 28% of Individuals have Alternative Insurance (One-Year Time Period)

|  | Massachusetts | | Kentucky | | United States | |
| --- | --- | --- | --- | --- | --- | --- |
|  | Status Quo | Expected | Status Quo | Expected | Status Quo | Expected |
| Fatal Overdoses | 922  (834 – 1,086) | +119  (+82 – +137)  +12.9% | 832  (700 – 958) | +46  (+27 – +70)  +5.5% | 21,528  (11,974 – 33,137) | +2,654  (+2,308 – +3,255)  +12.3% |
| Nonfatal Overdoses | 6,272  (5,424 – 7,639) | +811  (+501 – +986)  +12.9% | 5,661  (4,507 – 6,779) | +310  (+140 – +520)  +5.5% | 146,493  (60,314 – 246,652) | +18,063  (+14,760 – +23,098)  +12.3% |
| Total Cost | 1.89B  (1.83B – 1.95B) | +28.0M  (+22.1M – +33.6M)  +1.5% | 1.58B  (1.52B – 1.64B) | +10.2M  (+6.5M – +14.6M)  +0.6% | 37.0B  (34.0B – 40.1B) | +297.0M  (+23.7M – +586.2M)  +0.8% |
| Weeks on Medicaid | 4,510,512 | -858,876  -19.0% | 3,678,474 | -481,592  -13.1% | 91,271,419 | -17,379,576  -19.0% |
